# Multimodal Classification of Primary Liver Tumors on Multiphase CT: Internal Performance, Acquisition Artifacts, and Limited External Transportability

**DOI:** 10.64898/2026.11.28.26369195

**Authors:** Wen Xuezhi, Hamza El Massaoudy

**Affiliations:** School of Computer Science and School of Software, Nanjing University of Information Science and Technology, Nanjing 210044, China

**Keywords:** multiphase CT, primary liver tumor, hepatocellular carcinoma, intrahepatic cholangiocarcinoma, combined hepatocellular-cholangiocarcinoma, radiomics, deep learning, shortcut learning, external validation, domain shift

## Abstract

Differentiating hepatocellular carcinoma (HCC), intrahepatic cholangiocarcinoma (ICC), and combined hepatocellular-cholangiocarcinoma (cHCC-CCA) on multiphase contrast-enhanced computed tomography (CT) remains difficult, and internal performance may not transfer across cohorts. On the public Primary Liver Cancer Contrast-Enhanced CT Imaging Dataset (PLC-CECT; 94 HCC, 99 ICC, and 85 cHCC-CCA; 56 patients held out, whose results also guided the choice of CNN), we evaluated a multiphase three-dimensional convolutional neural network (CNN) trained with phase dropout, a radiomics-Light Gradient Boosting Machine model, and their late fusion with and without age and sex. CNN + radiomics reached a held-out macro-average area under the receiver operating characteristic curve (macro-AUC) of 0.952 (95% confidence interval, 0.906–0.985; 0.947 ± 0.003 over six CNN training seeds), but no fusion gain survived multiplicity adjustment, and age and sex added no discrimination. An audit of all 1,112 scans showed that acquisition is confounded with class: slice counts alone predicted the class (post hoc; held-out macro-AUC 0.85), and cHCC-CCA non-contrast scans had about 3.5 times fewer slices than the same patients’ portal-venous scans. Simulating a thick non-contrast reconstruction raised the CNN’s cHCC-CCA probability by 0.28 (0.24–0.33), and models retrained with slice density equalized still responded to it. On an external cohort with 5 mm slices (MCT-LTDiag: 103 HCC, 100 ICC), CNN + radiomics reached an HCC-versus-ICC AUC of 0.578 (0.500–0.657), at most marginally better than chance, and recognized 2 of 100 ICC patients; cHCC-CCA could not be validated externally. Giving the internal scans this slice spacing, estimated anatomically, lowered the internal HCC-versus-ICC AUC from 0.947 to 0.795 (a drop equal to 41% of the external loss; post hoc 95% CI 12–88%) and removed most ICC predictions; models retrained at this spacing were not better externally (0.627; *p* = 0.30) and called 191 of 203 patients cHCC-CCA. Internal performance on PLC-CECT partly reflects class-dependent acquisition, which plausibly contributes to the failed transfer by an amount these tests cannot determine; the models are not suitable for clinical use.

## 1 Introduction

Primary liver tumors differ in treatment, prognosis, and surgical management. Hepatocellular carcinoma (HCC) is the most common primary liver malignancy [1], intrahepatic cholangiocarcinoma (ICC) arises from biliary epithelium and follows a different course [2], and combined hepatocellular-cholangiocarcinoma (cHCC-CCA) is a rarer mixed-lineage tumor with overlapping features [3]. Multiphase contrast-enhanced computed tomography (CT) provides non-contrast, arterial, portal-venous, and delayed information, yet overlapping enhancement patterns make three-class differentiation difficult.

Deep learning and radiomics offer complementary approaches to liver-tumor characterization. Convolutional neural networks (CNNs) learn imaging representations directly from CT and have shown promising performance in lesion classification [4] and outcome prediction [5], and multiphase models use several contrast phases [6]. Radiomics summarizes lesion intensity, shape, and texture for conventional classifiers [7,8], but depends on segmentation, image geometry, intensity handling, and feature definitions. Fusion models combine imaging probabilities with clinical variables [9,10], yet most liver-CT fusion studies have been evaluated only within their development cohorts.

External evaluation is essential because performance can decline across institutions, scanners, protocols, and patient populations [11–13]. Public liver-CT cohorts may contain only one tumor class or incomplete phases, and unavailable external radiomic features or clinical covariates are often replaced with training values, which can make predictions appear stable when transport is poor [14]. Within one dataset, models can also exploit acquisition characteristics that correlate with the label, so-called shortcuts [15,16].

Three questions therefore motivate this study. First, does multimodal fusion improve internal HCC/ICC/cHCC-CCA classification beyond the independent imaging branches, and do age and sex add value? Second, does the public training dataset contain class-dependent acquisition artifacts, and do the models respond to them? Third, do the models transfer to another hospital, and how do phase requirements, cropping, masks, and missing features or covariates affect application to another cohort?

We developed a single-phase CNN comparator, a four-phase CNN trained with phase dropout, a PyRadiomics-LightGBM branch, and logistic-regression fusion of their probabilities with and without age and sex. The main contributions are:

1. A patient-level internal evaluation of single-phase CNN, multiphase CNN, radiomics, clinical, and probability-level fusion models for HCC, ICC, and cHCC-CCA, with repeated cross-validation and multiplicity-adjusted comparisons that do not establish a significant fusion gain.
2. A file-level audit of all 1,112 scans of the public Primary Liver Cancer Contrast-Enhanced CT Imaging Dataset (PLC-CECT) showing class-dependent acquisition, with counterfactual and acquisition-matched tests of the models’ response to it.
3. External validation on a two-class cohort from another hospital (MCT-LTDiag) with observed clinical variables and pre-specified mitigation strategies.
4. A separate HCC-only stress test on HCC-TACE-Seg with phase, preprocessing, and imputation audits.

## 2 Related Work

### 2.1 Deep Learning for Liver Tumor Classification

CNNs learn discriminative liver-lesion representations directly from contrast-enhanced CT. Early dynamic-CT work established deep liver-mass classification [4], and later studies used deeper networks, transfer learning, and augmentation for binary and multiclass tasks [17–19], with performance depending on cohort size, lesion sampling, and consistency between training and deployment images.

Multiphase systems combine non-contrast, arterial, portal-venous, and delayed representations and have shown strong discrimination [6,20,21]. Except for designs that accept a varying number of phases [21], they expect every phase to be available, correctly identified, and processed compatibly at inference time, and scanner, reconstruction, slice-thickness, and contrast-timing differences can change learned features [14].

### 2.2 Radiomics for Liver Tumor Classification

Liver radiomics has been used for HCC/ICC differentiation, microvascular-invasion prediction, treatment response, and survival modeling [10,22]. Radiomics has separated HCC from ICC [23] and cHCC-CCA from both [24], but three-way differentiation remains less studied because of rarity, class imbalance, and morphological overlap.

Radiomics is sensitive to segmentation, resampling, intensity handling, discretization, and extraction settings [14,25], and shape measurements require reliable physical spacing. Definitions standardized by the Image Biomarker Standardisation Initiative (IBSI), ComBat harmonization [26], and perturbation-based selection of robust features [27] reduce but do not remove these effects.

### 2.3 Multimodal Fusion in Medical Imaging

Multimodal fusion combines deep imaging, radiomics, and clinical information in diagnostic and prognostic tasks, including liver cancer [28,29]. Internal liver studies have reported gains from combining multiphase CT with clinical variables or deep features [30,31], and NMD-FusionNet combines multiphase CT in a dual-path network for liver-cancer diagnosis [32]; none shows that a fusion model stays stable when one branch is degraded or a clinical input is absent.

### 2.4 External Validation, Domain Shift, and Shortcut Learning in Medical AI

TRIPOD+AI [11] and methodological guidance [33] emphasize evaluation beyond the development setting, while systematic reviews show that external validation remains uncommon and often yields lower performance [12]. Models may exploit acquisition or workflow characteristics that do not persist elsewhere [13]; such shortcut learning, in which a nuisance variable correlated with the label replaces the pathology [15,16], can be detected by auditing the data and testing the model directly.

CT domain shift can arise from scanner manufacturer, tube voltage, current, slice thickness, reconstruction kernel, and iterative reconstruction strength [34,35]. Recent work extended deep learning and radiomics on CT and MRI to HCC subtypes and three-class differentiation [36,37], CT–MRI and dual-branch fusion [38–40], detection and segmentation [41–44], prognosis [45–48], and the effect of CT dose [49], and a public multiphase CT dataset was released [50].

### 2.5 Summary of Research Gap

Few liver-tumor studies combine a three-class internal task with an external failure-mode audit that separates branch performance from imputation and adapter effects. PLC-CECT [51,52] is the only public CT dataset with cHCC-CCA that we found; a recent study on its 278 patients reported a nested cross-validated area under the receiver operating characteristic curve (AUC) of 0.953 with radiomics, without external validation [53]. Whether acquisition differs by class in this dataset, and whether models exploit it, has not been examined.

## 3 Materials and Methods

The study addressed three-class HCC/ICC/cHCC-CCA classification on multiphase CT. Each branch was evaluated independently before fusion, and internal performance was separated from external evaluation. The architecture is summarized in Figure 1.

**Figure 1:**
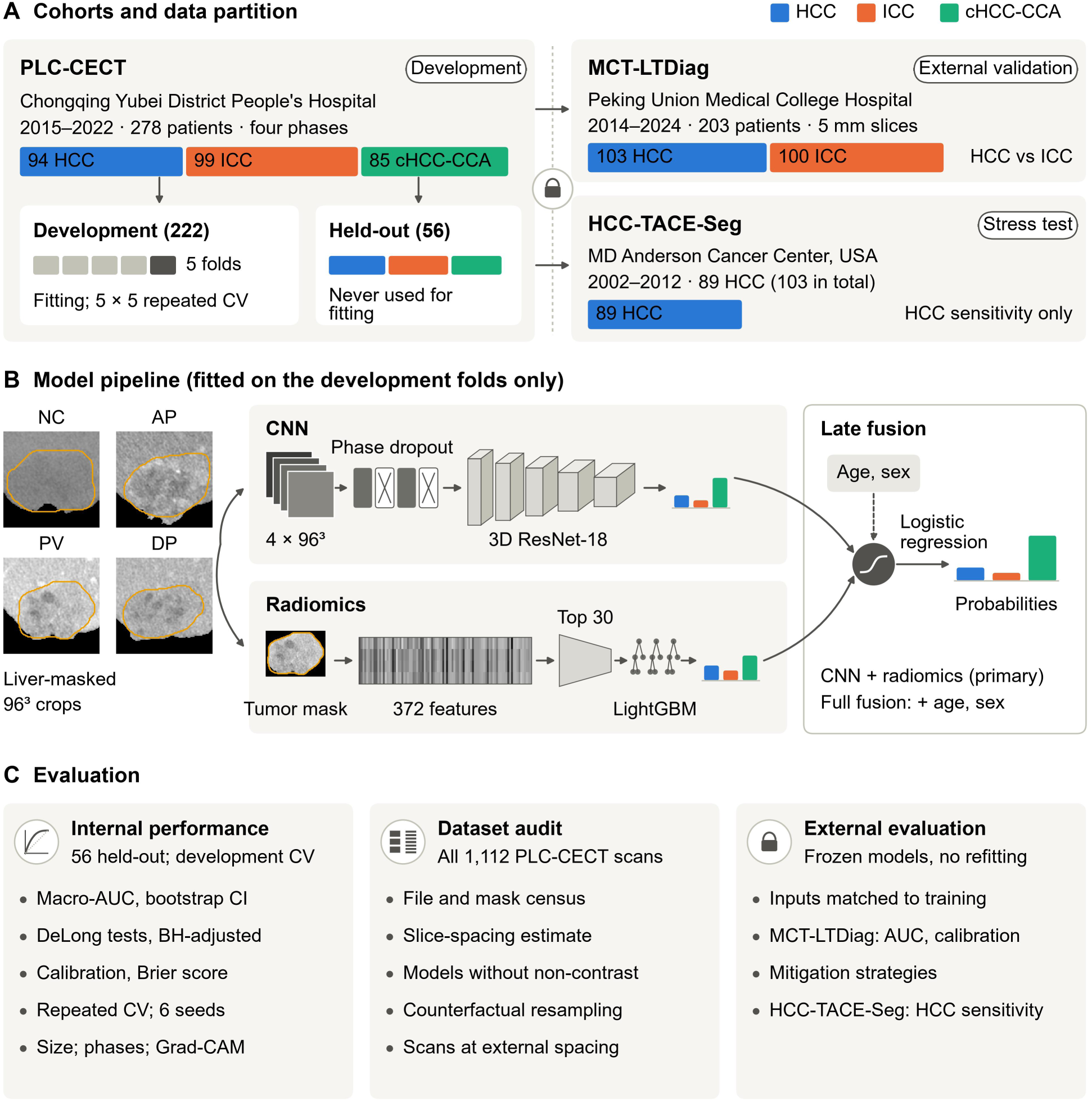
Study design. (A) Cohorts, roles, and class composition (bars to one scale; held-out set: 19 HCC, 20 ICC, and 17 cHCC-CCA). Models were developed only on PLC-CECT; the held-out set was never used for fitting, but its results were known when the main CNN was chosen (Section 3.5), and no model was fitted, tuned, or recalibrated on the external cohorts (padlock; Section 3.1). (B) Model pipeline, illustrated with the inputs and radiomic features of the cHCC-CCA patient of Figure 2: liver-masked 96³ crops of the four phases (amber, tumor mask), the CNN with phase dropout (training only), 30 features selected within each training fold, LightGBM, and logistic late fusion of out-of-fold probabilities; network blocks and probability bars are schematic. (C) Evaluation. Abbreviations: AP, arterial; AUC, area under the receiver operating characteristic curve; BH, Benjamini–Hochberg; cHCC-CCA, combined hepatocellular-cholangiocarcinoma; CI, confidence interval; CNN, convolutional neural network; CV, cross-validation; DP, delayed; HCC, hepatocellular carcinoma; ICC, intrahepatic cholangiocarcinoma; NC, non-contrast; PV, portal venous. Source data: PLC-CECT [51,52].

### 3.1 Study Design and Overall Workflow

The two-stage design separated internal model development from external transportability testing (Figure 1). No predictive model was fitted, tuned, or recalibrated on external data. Two analyses used external information: ComBat harmonization estimated its feature adjustments from the unlabeled MCT-LTDiag features (Section 3.8), and the acquisition-matched tests took their target slice spacing from the unlabeled MCT-LTDiag scans and their decision threshold from the labeled external AUC (Section 3.9). Phase dropout was introduced after the original CNN failed on the first external cohort; the revised main models were fixed before their external evaluation, and each external analysis was planned before it was run (order in Supplementary Methods S2).

The study is reported following TRIPOD+AI [11] (Supplementary Table S4). Each pre-specified analysis was planned with its decision rules in a dated analysis log before it was run; the log was not registered, and its plan sections were first published with the results, so pre-specification rests on our records. Deviations are reported, post hoc analyses are labeled as such, every run began by reproducing saved predictions and verifying input checksums, and the code is public (Availability of Data and Materials). Patients and the public were not involved.

### 3.2 Internal Cohort and Labels

The internal cohort was the public PLC-CECT V4 dataset from Science Data Bank [51,52]. It contains de-identified CT examinations acquired between 2015 and 2022 at one institution (Chongqing Yubei District People’s Hospital, China), with four phases and tumor diagnoses that the source study reported as histologically or cytologically confirmed [51].

We included the 278 primary liver cancers: 94 HCC (33.8%), 99 ICC (35.6%), and 85 cHCC-CCA (30.6%), and excluded the 83 normal controls. Age and sex (Table 1) were unresolved for three patients and retained as missing rather than assigned.

**Table 1:**
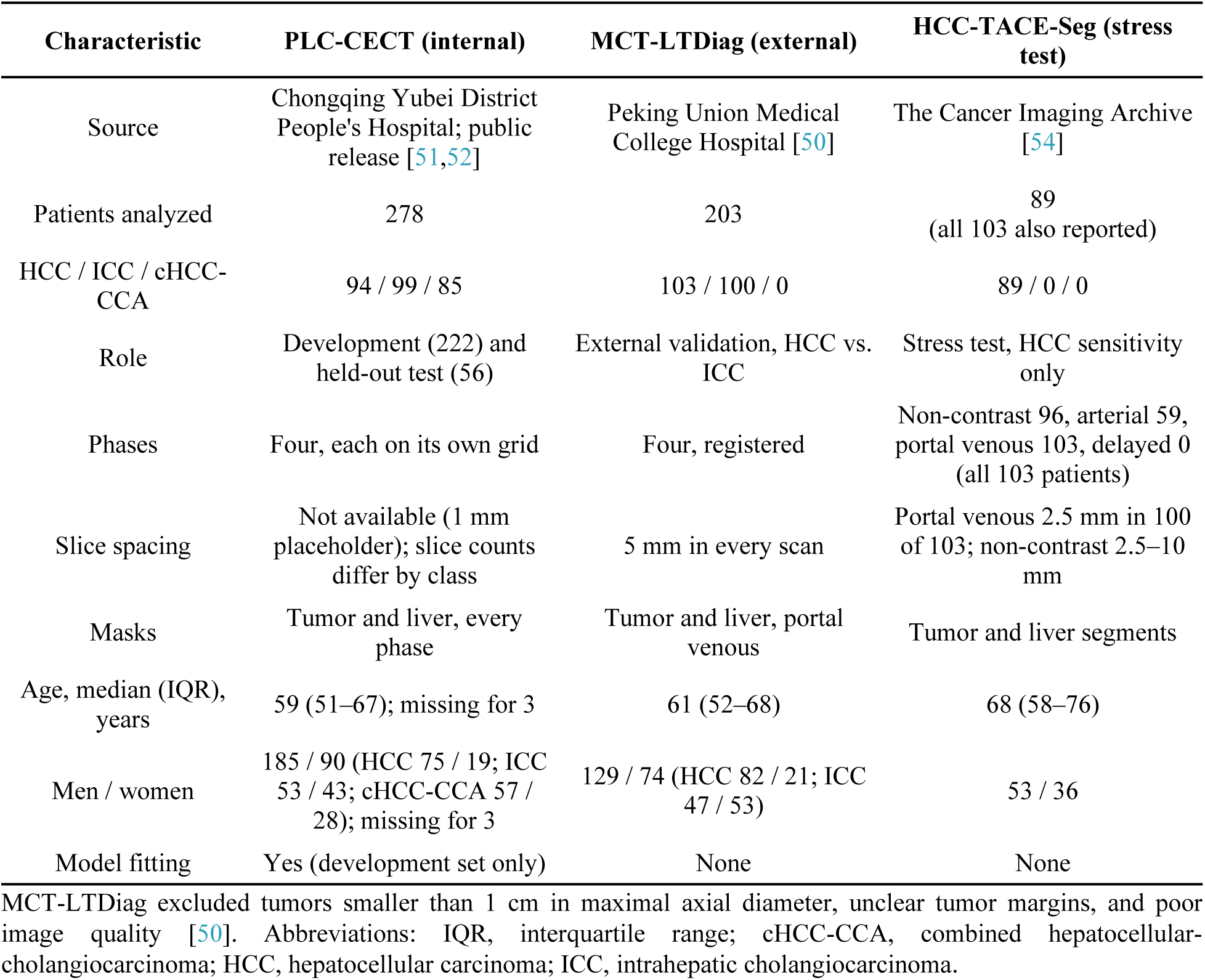
Characteristics and roles of the three cohorts.

| **Characteristic** | **PLC-CECT (internal)** | **MCT-LTDiag (external)** | **HCC-TACE-Seg (stress test)** |
|---|---|---|---|
| Source | Chongqing Yubei District People's Hospital; public release [51,52] | Peking Union Medical College Hospital [50] | The Cancer Imaging Archive [54] |
| Patients analyzed | 278 | 203 | 89<br>(all 103 also reported) |
| HCC / ICC / cHCC-CCA | 94 / 99 / 85 | 103 / 100 / 0 | 89 / 0 / 0 |
| Role | Development (222) and held-out test (56) | External validation, HCC vs. ICC | Stress test, HCC sensitivity only |
| Phases | Four, each on its own grid | Four, registered | Non-contrast 96, arterial 59, portal venous 103, delayed 0 (all 103 patients) |
| Slice spacing | Not available (1 mm placeholder); slice counts differ by class | 5 mm in every scan | Portal venous 2.5 mm in 100 of 103; non-contrast 2.5–10 mm |
| Masks | Tumor and liver, every phase | Tumor and liver, portal venous | Tumor and liver segments |
| Age, median (IQR), years | 59 (51–67); missing for 3 | 61 (52–68) | 68 (58–76) |
| Men / women | 185 / 90 (HCC 75 / 19; ICC 53 / 43; cHCC-CCA 57 / 28); missing for 3 | 129 / 74 (HCC 82 / 21; ICC 47 / 53) | 53 / 36 |
| Model fitting | Yes (development set only) | None | None |

MCT-LTDiag excluded tumors smaller than 1 cm in maximal axial diameter, unclear tumor margins, and poor image quality [50]. Abbreviations: IQR, interquartile range; cHCC-CCA, combined hepatocellular-cholangiocarcinoma; HCC, hepatocellular carcinoma; ICC, intrahepatic cholangiocarcinoma.

Patients were split into 222 development and 56 held-out cases by class-stratified patient-level sampling with seed 42, and the development set into five stratified folds. All phases of a patient stayed in one partition, patient disjointness was verified programmatically, and the held-out set was used neither for checkpoint selection nor for meta-learner fitting.

### 3.3 External Cohorts and Stress-Test Protocol

MCT-LTDiag [50], a public multi-phase CT dataset for liver-tumor diagnosis (Harvard Dataverse, version 3.1) and the external validation cohort, contains four-phase CT acquired between 2014 and 2024 at Peking Union Medical College Hospital, registered to the portal-venous phase, with pathological or clinical diagnoses and tumor and liver masks from the dataset authors; the metadata do not state which diagnoses were pathological. It contains no cHCC-CCA; we used all 103 HCC and 100 ICC patients. All scans had 5 mm slices (in-plane 0.56–0.96 mm; several scanner manufacturers), and 23 patients had prior chemotherapy or transarterial chemoembolization (TACE). The tumor lay at least 90% inside the liver mask in 82 HCC and 82 ICC patients (median share 0.98 in both classes).

HCC-TACE-Seg from The Cancer Imaging Archive (TCIA) [54], with pre- and post-TACE imaging of 105 HCC patients and Digital Imaging and Communications in Medicine segmentation (DICOM-SEG) tumor annotations, served only as an HCC-recognition stress test, because a single-class cohort allows neither AUC nor specificity. Phases were assigned, tumor masks selected, and density quality control applied by predefined rules (103 patients retained; Supplementary Methods S1 and S2); the portal-venous input was the segmented series, but the non-contrast and arterial inputs of about half of the patients came from a later examination. By a rule fixed before the repaired evaluation, 14 patients whose inputs came from series with two interleaved scans were excluded (n = 89; all 103 reported alongside).

### 3.4 Image Acquisition and Preprocessing

#### 3.4.1 Source acquisition

Source CT examinations were acquired within two weeks before resection or biopsy with Canon 64-slice or Philips 128-slice scanners and standardized four-phase protocols [51]; according to the source publication, scans used 120 kV, a slice thickness of 0.8 mm, and automatic bolus tracking, but the released files indicate class-dependent slice spacing (Section 4.6).

#### 3.4.2 Source-side conversion and annotations

DICOM series were converted to NIfTI with SimpleITK [55], clipped to [−200, 200] Hounsfield units (HU), and rescaled to 0–255 before public release [52]; the volumes cover the liver closely (a median of 91–98% of slices contain liver, by class and phase), and the headers carry a 1 × 1 × 1 mm placeholder spacing, so the true voxel size is not available. Liver masks were generated with a pretrained segmentation model and refined in ITK-SNAP [56], and two radiologists delineated tumors in all four phases with consensus reconciliation (inter-rater Dice 0.76 ± 0.06 [51]).

#### 3.4.3 Internal preprocessing

Each phase was independently liver-masked and cropped to a region of 96 × 96 × 96 voxels centered on that phase’s tumor-mask centroid. The four lesion-centered crops were then stacked as channels for the multiphase CNN. No interphase registration was performed, because the released files carry no physical spacing, so matching tensor locations were not guaranteed to represent identical anatomy (Section 4.5 quantifies the alignment); liver masking also set tumor voxels outside the released liver mask to zero (Section 4.6).

#### 3.4.4 Branch-specific intensity handling

CNN inputs were converted to float32 and z-score normalized per phase on non-zero liver voxels. Radiomics used the cached 0–255 crops without additional normalization [57].

#### 3.4.5 External preprocessing

External scans were brought to the orientation and nominal in-plane pixel size (0.78 mm) of the training arrays, with the slices kept, by rules fixed before any model saw the data (Supplementary Methods S2; variants in Supplementary Table S1).

### 3.5 CNN Branches

The single-phase comparator and multiphase branch used randomly initialized MONAI 3D ResNet-18 networks [58,59], configured for three output classes. The single-phase network (approximately 33.2 million trainable parameters) received portal-venous CT. The multiphase input stacked non-contrast, arterial, portal-venous, and delayed lesion-centered crops.

Five fold-specific models were trained with class-weighted cross-entropy, Adam (learning rate 1 × 10⁻⁴; weight decay 1 × 10⁻⁵) [60], cosine annealing over 40 epochs [61], batch size 4, and mixed precision (augmentation in Supplementary Methods S3). For the single-phase comparator and the original multiphase CNN, class weights came from complete development labels, and the checkpoint with the highest validation macro-AUC of each outer fold supplied the saved probabilities, which makes their cross-validation estimates optimistic. The main CNN took both from an inner 20% validation split of each fold’s training patients and was trained with phase dropout [62,63] (all phases kept with probability 0.5; otherwise each phase dropped with probability 0.5, keeping at least one). It was chosen among three candidates (the original CNN and the corrected protocol without and with phase dropout) for its robustness to the missing-phase patterns of the external cohorts, with the internal results, including the held-out results, known. Held-out and external predictions averaged the five fold models, and the main CNN was also retrained with five further training seeds (Supplementary Methods S8).

### 3.6 Radiomics Branch

PyRadiomics features, which largely follow the IBSI definitions [25], were extracted from the tumor portion retained within each fixed phase crop [57]: 107 original-image features per phase from the shape, first-order, and five texture classes, with bin width 5, three-dimensional computation, and no filtering, additional normalization, or resampling (Supplementary Methods S3).

Neither the released files nor the cached arrays preserved source geometry, so extraction used unit spacing, and shape outputs are voxel-grid descriptors rather than physical volumes, surface areas, or distances; the 14 shape features per phase were therefore removed, leaving 372 candidates per patient.

Feature selection was repeated independently in each training fold: features with standard deviation ≤1 × 10⁻¹⁰ were removed, highly correlated variables were pruned at |r| > 0.95, and the top 30 analysis of variance (ANOVA) F-score features were selected. Selected features were imputed and standardized using training-fold statistics, then classified with a Light Gradient Boosting Machine (LightGBM) [64] with balanced class weighting and fixed settings (Supplementary Methods S3).

### 3.7 Clinical Variables and Late-Fusion Model

Age and sex were the only clinical variables (male 1, female 0; the unresolved entries, one in development and two held-out, remained missing). No laboratory or staging variables were available. For each development patient, multiphase-CNN and radiomics probabilities came from a fold-specific model that did not train on that patient, and these out-of-fold probabilities trained the fusion logistic-regression models.

**Full fusion** used eight ordered features: three multiphase-CNN probabilities, three radiomics probabilities, age, and sex; **CNN + radiomics** used the six probabilities alone and was pre-specified as the primary model for external evaluation because it needs no clinical input. Clinical-only, CNN-only, radiomics-only, and CNN + radiomics variants formed the ablation analysis.

Each fold imputed missing age and sex and standardized features with training-fold statistics. Multinomial logistic regression used L2 regularization (C = 1), balanced class weights, 2,000 iterations, and seed 42, without hyperparameter search; held-out and external probabilities were averaged across the five meta-learners, and the clinical model used the same settings.

### 3.8 Variants for Robustness and Mitigation

Each variant was evaluated once next to the main models, which remained primary regardless of the results (Supplementary Methods S4): models without the non-contrast phase; adaptive cropping (cube side max(96, 1.2 × the largest tumor extent), resampled to 96³); scanner-variation training [65]; test-time histogram matching [66]; ComBat harmonization of radiomic features [26], with adjustments estimated from the 203 unlabeled MCT-LTDiag patients; radiomic features with an intraclass correlation [67] of at least 0.90 under five perturbations [27]; and a pre-specified mitigated fusion.

### 3.9 Dataset Audit, Counterfactual Tests, and Acquisition-Matched Retraining

For all 1,112 PLC-CECT scans, we recorded slice counts, storage format, header spacing, intensity range, and empty or misaligned masks. Because the liver’s height-to-width proportions are similar between patients, the ratio of liver-containing slices to maximal in-plane liver width estimates the ratio of in-plane pixel size to slice spacing; by a rule fixed before the census, after slice-count differences had been noticed, class medians differing more than 1.5-fold indicate different slice spacing (on MCT-LTDiag, with 5 mm slices throughout, the HCC and ICC medians differed 1.02-fold; Supplementary Methods S5). Models retrained without the non-contrast phase were judged partly dependent on its artifact if the held-out macro-AUC fell by more than 0.03 or cHCC-CCA recall by at least 0.15 (our threshold for the plan’s ‘clear fall’).

A counterfactual test changed only the number of slices of each internal scan, by linear resampling along the slice axis, and predicted with the frozen models: HCC scans were made ICC-like and ICC scans HCC-like in slice density, and the cHCC-CCA non-contrast artifact was injected into HCC and ICC scans (0.29 × the portal-venous slice count) and repaired in cHCC-CCA scans, each with a matched smoothing control (resampling down and back). Reliance was to be claimed only if both directions moved the score toward the simulated class by at least 0.05, with bootstrap 95% confidence intervals (CIs) excluding zero, and the smoothing control by less than 0.05 (Supplementary Methods S5 and Table S6). Equalized retraining, planned after this test, resampled every scan to the development portal-venous median ratio (0.447) and retrained all models (Supplementary Methods S6).

Two acquisition-matched tests gave the internal scans the anatomically estimated slice spacing of MCT-LTDiag (ratio 0.117) by slab averaging, as in a thick reconstruction (Supplementary Methods S8). The first applied the frozen models; its pre-specified outcome was the held-out HCC-versus-ICC AUC of CNN + radiomics, read as reproducing most of the external loss below 0.763, midway between the internal 0.947 and the external 0.578, and part of it above, each only if the paired bootstrap CI excluded zero. A blur-only control interpolated the averaged slices back to the original count, and a slab-averaged thick non-contrast reconstruction was injected under the counterfactual rules. The second retrained every model at this spacing (Supplementary Methods S8).

### 3.10 External Evaluation and Radiomics Imputation Control

The primary external outcome, fixed before evaluation, was the HCC-versus-ICC AUC of CNN + radiomics on MCT-LTDiag, using the score p(HCC)/[p(HCC) + p(ICC)] with a DeLong 95% CI [68]; every further external analysis was evaluated once. Secondary outcomes were the AUCs of all models, with paired comparisons of the two CNNs, full fusion versus CNN + radiomics, and radiomics versus the CNN; at the internal decision rule (the most probable of the three classes), HCC sensitivity, ICC recall, the share of ICC patients not called HCC, and three-class accuracy; and calibration. Mitigation comparisons used paired DeLong tests with Benjamini–Hochberg adjustment within the two families of comparisons defined by the analysis runs (9 and 17 comparisons, two of them post hoc; Supplementary Table S9). On HCC-TACE-Seg, HCC sensitivity with exact Clopper–Pearson CIs [69] and the predicted classes were evaluated after each pipeline correction in turn (Supplementary Table S10).

In HCC-TACE-Seg, missing phases left radiomic features unavailable, and SimpleImputer replaced unavailable cells with training-fold medians; a control in which every feature was replaced by its training-fold median tested whether the replacement values alone could produce the predictions.

### 3.11 Statistical Analysis

The primary internal metric was the held-out macro one-vs-rest AUC across HCC, ICC, and cHCC-CCA (macro-AUC). Secondary metrics were accuracy, macro-F1, macro precision, per-class recall and precision, and calibration.

Cross-validation results are mean ± standard deviation (SD) across five folds. The pipeline was also run in five repeats of five-fold cross-validation, each evaluated on the held-out set: repeat 0 used the original folds and the saved models, and repeats 1–4 retrained every model on new folds. Held-out metrics used the five-model probability ensemble, and patient-level bootstrap intervals used 2,000 whole-patient resamples with seed 42 (2.5th and 97.5th percentiles).

The pre-specified primary internal comparison was full fusion versus CNN + radiomics (paired bootstrap of the macro-AUC difference). Held-out AUCs of all six pairs of the four main models were compared with paired one-vs-rest DeLong tests. Raw two-sided *p*-values were exploratory, with Bonferroni and Benjamini–Hochberg adjustments across these 18 comparisons [70]; the six pairwise bootstrap comparisons were Bonferroni-adjusted. Calibration was summarized by calibration-in-the-large (intercept with the slope fixed at 1), slope, and Brier score [71], without recalibration, and meta-learner optimism by Harrell’s bootstrap [72] and a fully nested evaluation planned before it was run (Supplementary Methods S7).

A lesion-size baseline used balanced multinomial logistic regression on log(portal-venous tumor-mask voxel count + 1) under the same five development folds.

Analyses used Python 3.13 with PyTorch 2.11, MONAI 1.6.1, PyRadiomics 3.1.1 (development build 3.1.1.dev111), LightGBM 4.6.0, scikit-learn 1.6.1. The two submitted CNNs were trained earlier with versions not all recorded. Seed 42 was used unless stated otherwise. The study size was fixed by the public datasets, and precision is shown by the CIs.

## 4 Results

### 4.1 Cohort Characteristics and Domain Shift

Table 1 summarizes the cohorts; no HCC-TACE-Seg patient had a delayed phase.

### 4.2 Internal Three-Class Classification Performance

Across the seven configurations (Table 2), CNN + radiomics achieved held-out macro-AUC 0.952 (95% CI, 0.906–0.985) and accuracy 0.786 (44/56), with full fusion at 0.951 (Figure 3A); across five repeats of five-fold cross-validation, its pooled out-of-fold macro-AUC was 0.942 ± 0.011. Repeat 0, the saved models on the original folds, gave the highest out-of-fold values (Figure 3B), partly because the saved CNN was a favorable draw: its out-of-fold macro-AUC (0.943) exceeded all six retrainings (0.913– 0.924), although the out-of-fold HCC-versus-ICC AUC of CNN + radiomics (0.963) did not (0.953–0.965). Its held-out value was the highest of the five repeats (mean 0.947) and of six CNN training seeds (by 0.004; CNN + radiomics 0.947 ± 0.003; CNN 0.910 ± 0.009; Supplementary Table S8).

**Figure 2:**
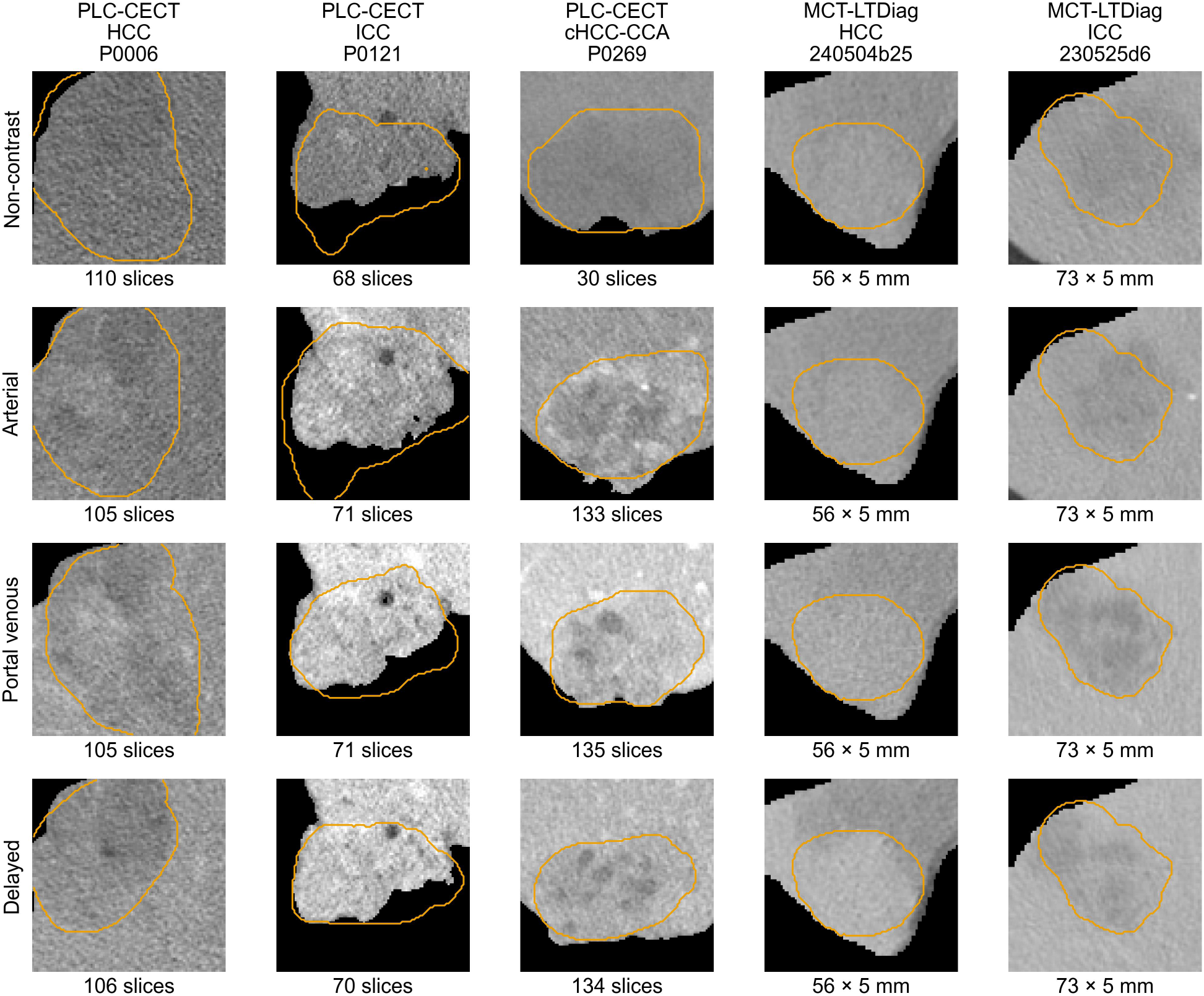
Model inputs of one patient per class and cohort. Patients were chosen by rule (nearest the class median portal-venous tumor size). Each tile is the central slice of the liver-masked 96³ crop of one phase as given to the models; amber contours show the tumor mask; labels give the slice count of the original PLC-CECT scan (placeholder header spacing) or the slice count and thickness for MCT-LTDiag. PLC-CECT phases are cropped independently, and MCT-LTDiag phases share one crop. Black regions inside a tumor contour (ICC P0121) are tumor voxels outside the released liver mask (Section 4.6). The examples illustrate the inputs, not the acquisition differences (the ICC example has fewer slices than most ICC scans). Source data: PLC-CECT [51,52] and MCT-LTDiag [50].

**Figure 3:**
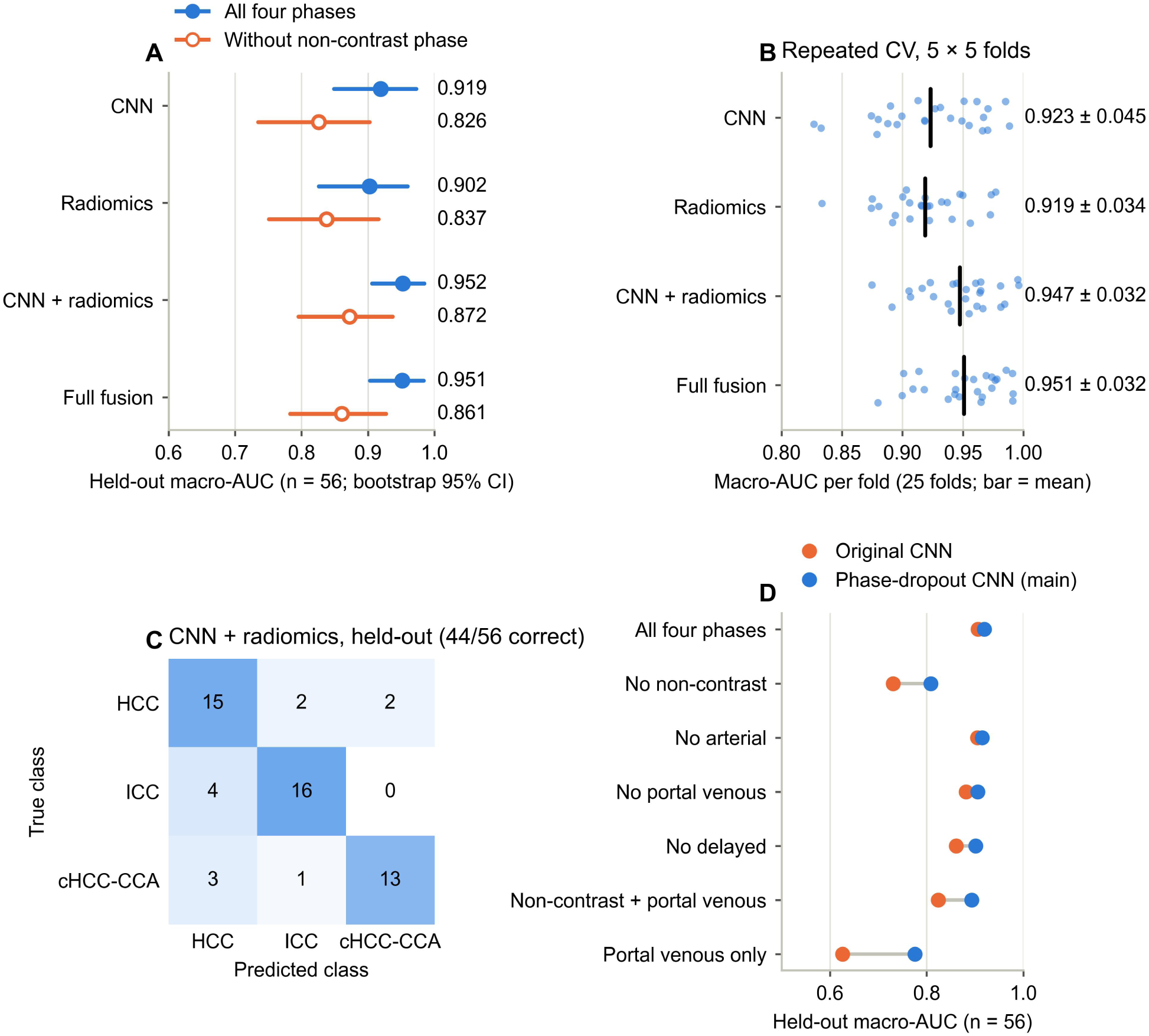
Internal performance on PLC-CECT. (A) Held-out macro-AUC (n = 56; bootstrap 95% CI; numbers give the point estimates) with all four phases and for models trained without the non-contrast phase. (B) Macro-AUC of each of the 25 folds of the five repeated five-fold cross-validations (repeat 0 with the saved models; 222 development patients); bars and numbers give the mean ± SD over the 25 folds, which differs from the pooled out-of-fold value per repeat in Table 2 (for example, 0.947 ± 0.032 vs. 0.942 ± 0.011 for CNN + radiomics). (C) Confusion matrix of CNN + radiomics on the held-out set. (D) Held-out macro-AUC when phases are removed at test time, for the original CNN and the phase-dropout CNN. Source data: PLC-CECT [51,52].

**Table 2:** Internal performance on PLC-CECT.

| **Model** | **Held-out macro-AUC (95% CI)** | **Accuracy / macro-F1** | **CV, original folds** | **Repeated CV, out-of-fold** | **Held-out, without non-contrast phase** |
|---|---|---|---|---|---|
| Clinical (age, sex) | 0.614 (0.499–0.721) | 0.429 / 0.418 | 0.649 ± 0.073 | — | — |
| Single-phase CNN (portal venous) | 0.860 (0.784–0.928) | 0.696 / 0.685 | 0.912 ± 0.048 | — | — |
| Original CNN | 0.906 (0.829–0.971) | 0.821 / 0.818 | 0.951 ± 0.040 | — | — |
| Phase-dropout CNN (main) | 0.919 (0.849–0.973) | 0.786 / 0.791 | 0.942 ± 0.065 | 0.918 ± 0.018 | 0.826 (0.734–0.902) |
| Radiomics (no shape features) | 0.902 (0.826–0.960) | 0.768 / 0.769 | 0.914 ± 0.036 | 0.918 ± 0.005 | 0.837 (0.751–0.916) |
| CNN + radiomics | 0.952 (0.906–0.985) | 0.786 / 0.788 | 0.960 ± 0.042 | 0.942 ± 0.011 | 0.872 (0.795–0.937) |
| Full fusion (+ age, sex) | 0.951 (0.903–0.984) | 0.786 / 0.787 | 0.967 ± 0.031 | 0.947 ± 0.011 | 0.861 (0.783–0.927) |

Held-out: 56 patients, 2,000-sample bootstrap CI. CV, original folds: mean ± SD of the five fold AUCs (222 development patients); optimistic for the single-phase and original CNN, whose checkpoints were chosen on the same outer folds. Repeated CV: mean ± SD over five repeats of the pooled out-of-fold macro-AUC (repeat 0: saved models on the original folds; repeats 1–4: every model retrained on new folds). Without non-contrast phase: models retrained without it. Fusions use the phase-dropout CNN. —, not evaluated. Abbreviations: AUC, area under the receiver operating characteristic curve; CI, confidence interval; CNN, convolutional neural network; CV, cross-validation; SD, standard deviation. Fully nested stacking (Section 4.4): out-of-fold macro-AUC 0.948 ± 0.012 for CNN + radiomics and 0.952 ± 0.011 for full fusion over the five repeats. Lesion-size baseline (log tumor voxel count): CV 0.633 ± 0.090, although voxel counts also reflect the class-dependent slice spacing. Third CNN candidate, the corrected protocol without phase dropout: held-out 0.914 (0.840–0.971), CV 0.932 ± 0.048. Over six CNN training seeds, held-out: CNN 0.910 ± 0.009, CNN + radiomics 0.947 ± 0.003, full fusion 0.942 ± 0.005 (Supplementary Table S8).

Among the branches, the phase-dropout CNN was strongest (held-out AUC 0.919), and age and sex alone reached 0.614 (95% CI, 0.499–0.721); the original CNN had the highest held-out accuracy and macro-F1 (0.821 and 0.818). Because the main CNN was chosen with these held-out results known, the held-out estimates of the CNN and the fusions may be optimistic by an unquantified amount that their bootstrap CIs do not include; the three CNN candidates differed by at most 0.013 (0.906–0.919), and with the original CNN the conclusions were the same (CNN + radiomics 0.949 internally, 0.580 on MCT-LTDiag).

### 4.3 Per-Class Performance

For CNN + radiomics, one-vs-rest AUCs were 0.935 for HCC, 0.963 for ICC, and 0.959 for cHCC-CCA (confusion matrix in Figure 3C). Recall/precision were 0.789/0.682 for HCC, 0.800/0.842 for ICC, and 0.765/0.867 for cHCC-CCA (specificity 0.81, 0.92, and 0.95), with macro-F1 0.788 and macro precision 0.797; precision reflects the near-balanced class mix (30.6% cHCC-CCA) and would differ at clinical prevalence.

### 4.4 Statistical Comparisons

Across the 18 exploratory DeLong tests, the smallest raw *p*-value was 0.011 for CNN + radiomics versus radiomics in ICC (AUC 0.963 vs. 0.858); the adjusted values were 0.20 (Bonferroni) and 0.13 (Benjamini–Hochberg), and no comparison remained significant after either adjustment (Table 3).

**Table 3:**
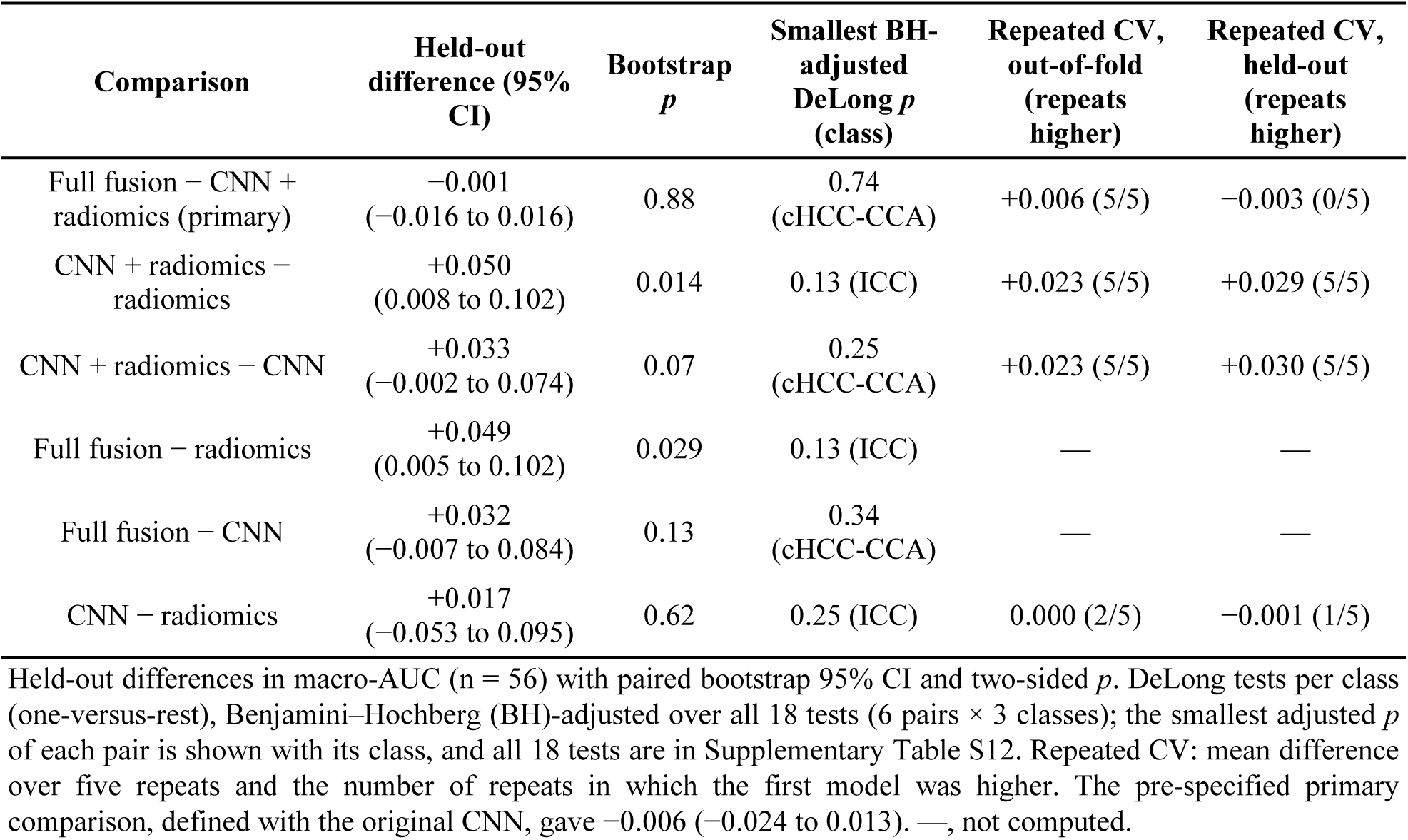
Pairwise comparisons of the main models on PLC-CECT.

Age and sex added no measurable discrimination (full fusion and CNN + radiomics differed by at most 0.006). CNN + radiomics was better than either branch in all five repeats, and its held-out bootstrap CI against radiomics excluded zero (*p* = 0.014; Bonferroni-adjusted 0.08) in the most favorable of the five repeats (mean difference +0.029), so the gain from fusion is consistent but not statistically established. Fully nested stacking revealed no optimism from the stacking (optimism −0.006; Harrell’s bootstrap 0.007; Table 2 note), and nested CNN + radiomics stayed above both branches in all five repeats; the choice of the main CNN lies outside this nesting. Internally, the one-versus-rest calibration slopes of CNN + radiomics were 0.82–1.12, imprecise with 17–20 patients per class, whereas radiomics alone was overconfident for HCC and ICC (slopes 0.55 and 0.43).

### 4.5 Ablation Analyses

With the original CNN, removing phases at test time sharply reduced the held-out macro-AUC (no delayed phase 0.861; non-contrast and portal-venous phases only 0.824; portal-venous phase only 0.626) and shifted predictions from HCC to ICC (HCC recall 0.21 and 0.00 for the first two patterns; Figure 3D). The phase-dropout CNN performed similarly on complete inputs (0.919 vs. 0.914 for the corrected protocol without dropout) and kept 0.901, 0.893, and 0.775 for these patterns, with an HCC recall of 0.79 in the first two, but fell to 0.809 without the non-contrast phase (HCC recall 0.58).

The fixed crop kept every portal-venous tumor voxel in 124 of 278 patients (44.6%) and less than 90% in 67 (24.1%; 37 HCC, 12 ICC, and 18 cHCC-CCA; Figure 4A); median retention was 99.89% and volume-weighted retention 61.46%. Performance was similar across thirds of tumor voxel count (out-of-fold CNN + radiomics 0.939–0.964; Figure 4B) and of in-plane tumor extent (0.940–0.962; Supplementary Table S11), although the class mix differed strongly between thirds, and truncated tumors were not classified worse (0.948 vs. 0.953). The independently centered phases overlapped the portal-venous crop well (tumor Dice 0.76–0.88 in the arterial and delayed phases and 0.73–0.80 in the HCC and ICC non-contrast phases), except the cHCC-CCA non-contrast phase (0.39). The adaptive crop did not help (held-out CNN 0.872 vs. 0.919; CNN + radiomics 0.948 vs. 0.952; CNN external AUC 0.532 vs. 0.528; Figure 4C).

**Figure 4:**
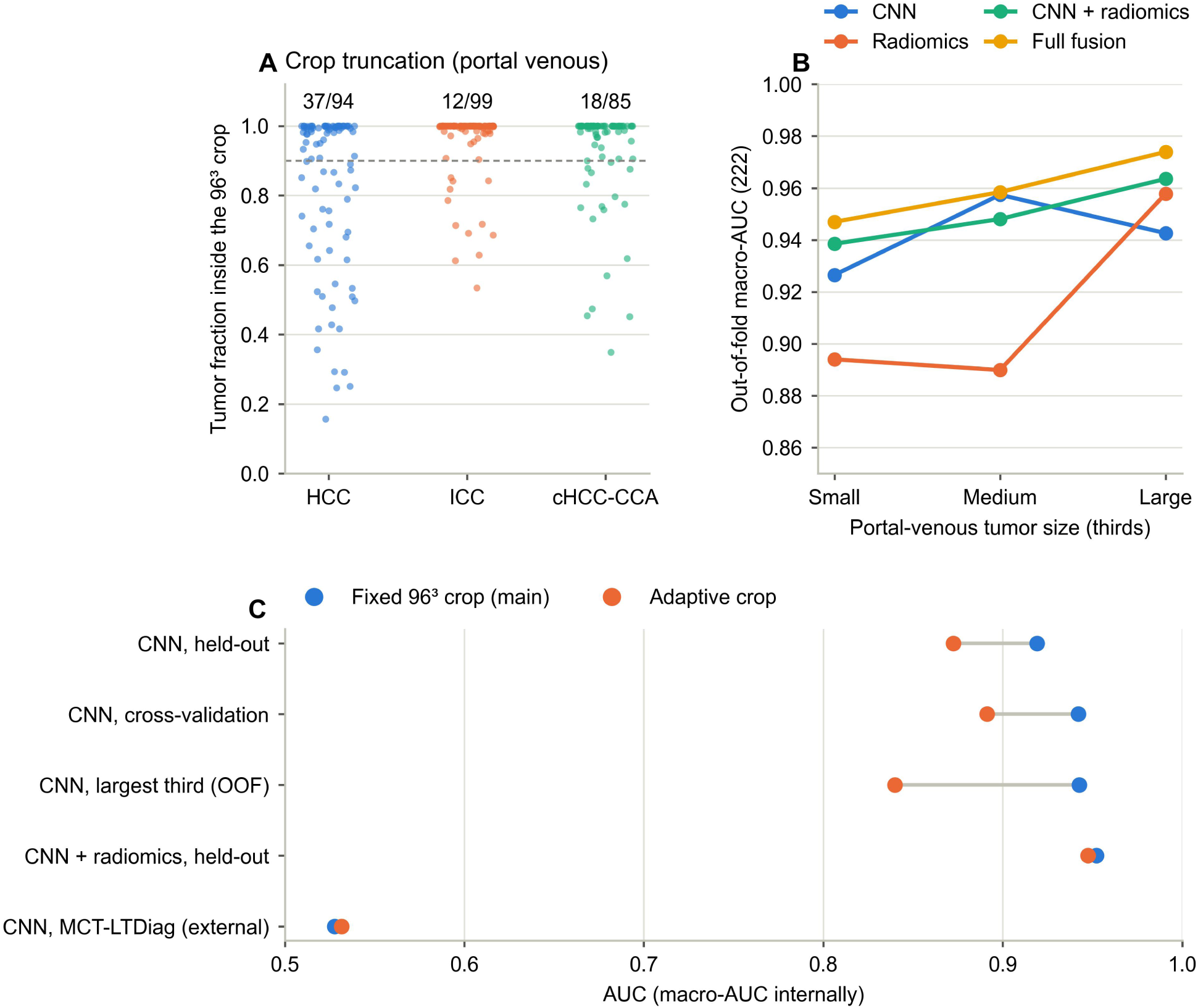
Tumor size, crop truncation, and adaptive cropping. (A) Share of each portal-venous tumor mask inside the fixed 96³ crop; numbers give tumors with less than 90% inside. (B) Out-of-fold macro-AUC (222 development patients) by third of portal-venous tumor size (cut-offs from the development set). (C) Fixed versus adaptive crop: CNN held-out, cross-validation, and largest size third (out-of-fold, OOF); CNN + radiomics held-out; and the CNN on MCT-LTDiag (HCC-versus-ICC AUC). Source data: PLC-CECT [51,52] and MCT-LTDiag [50].

### 4.6 Acquisition Artifacts in PLC-CECT

Patient numbers were assigned in class blocks, and slice counts differed systematically by class in every phase (Table 4, Figure 5A), whereas all MCT-LTDiag scans had 5 mm slices (Figure 5B). The ratio of liver slices to liver width differed 2.2- to 2.3-fold between classes in the contrast phases, with a similar share of slices containing liver: by the pre-specified rule, ICC scans have roughly half the slice spacing of HCC scans. cHCC-CCA non-contrast scans had a median of 34 slices against 126 in the portal-venous phase, consistent with an about 3.5-fold thicker reconstruction (Figure 6A). MCT-LTDiag scans had a ratio of 0.117, close to the cHCC-CCA non-contrast scans (0.13) and far from every internal contrast-phase class median (0.30–0.70). Three-channel storage did not change the inputs (Table 4).

**Figure 5:**
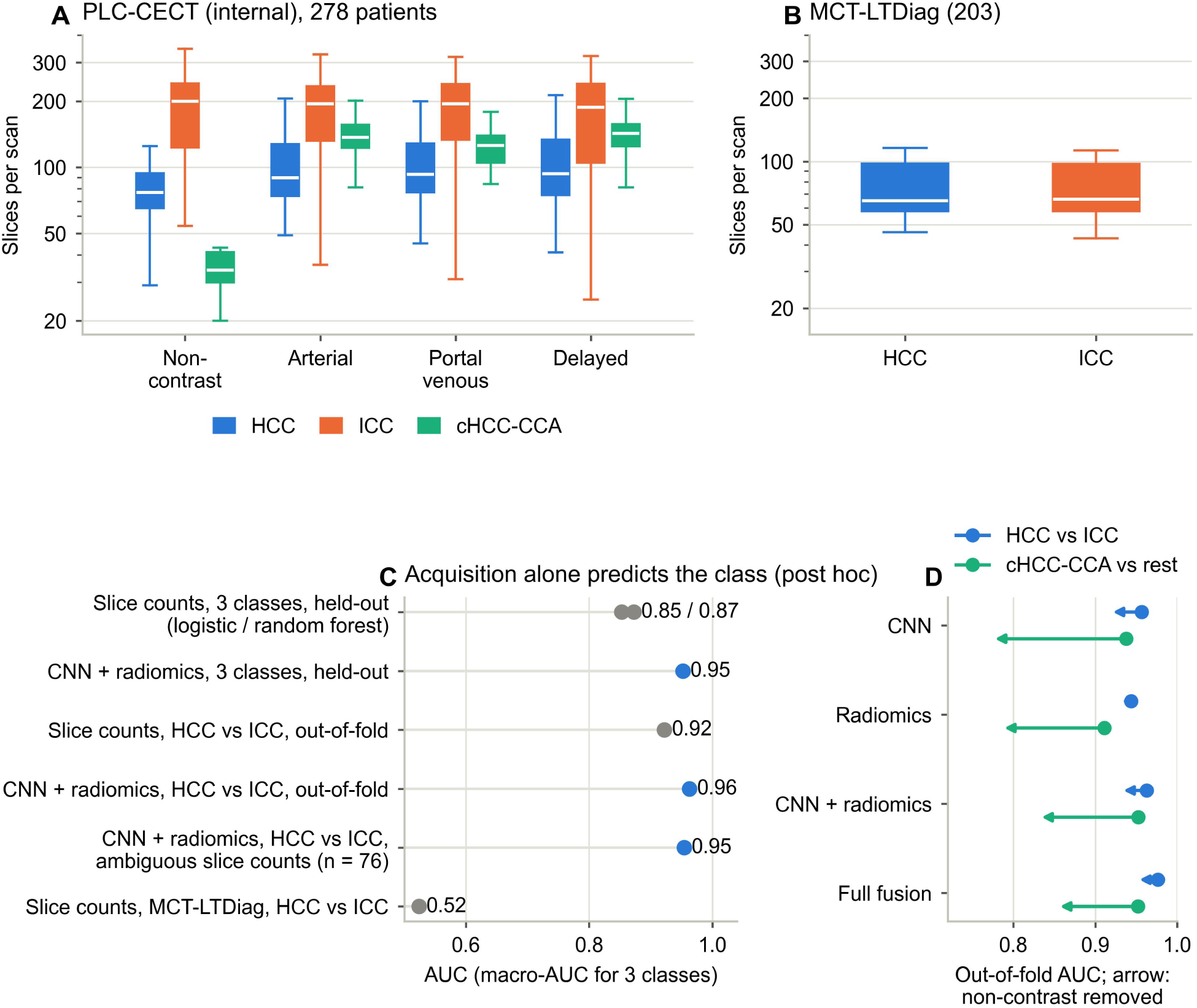
Acquisition confounded with class in PLC-CECT. (A) Slices per scan by class and phase in PLC-CECT (278 patients; logarithmic scale). (B) Slices per scan in MCT-LTDiag (all scans 5 mm). (C) Post hoc: discrimination by slice counts alone compared with CNN + radiomics; ‘ambiguous’ denotes the middle half of the slice-only score, within which slice counts alone still reach 0.855. (D) Post hoc: change in out-of-fold AUC when the non-contrast phase is removed, for HCC versus ICC and for cHCC-CCA versus the rest. Boxes show the median and interquartile range; whiskers extend to 1.5 × IQR. Source data: PLC-CECT [51,52] and MCT-LTDiag [50].

**Figure 6:**
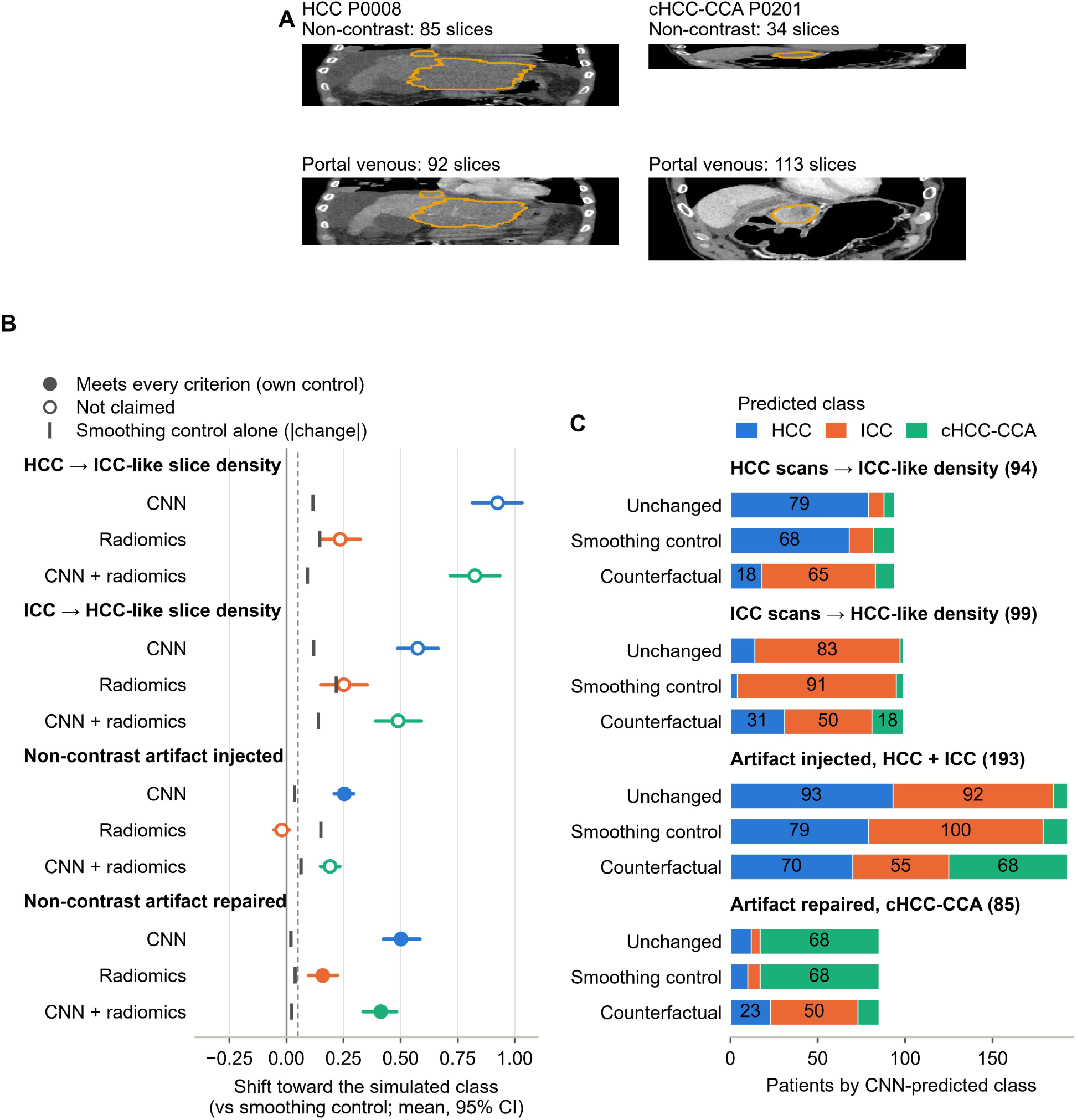
Counterfactual slice-resampling test. (A) Coronal sections through the tumor in stored voxels (one per slice) of the non-contrast and portal-venous scans of a randomly chosen HCC and cHCC-CCA patient: the cHCC-CCA non-contrast scan covers the same anatomy with 34 instead of 113 slices. (B) Mean shift of the tested score against the matched smoothing control (bootstrap 95% CI): p(ICC) − p(HCC) for slice density, p(cHCC-CCA) for the artifact, positive toward the simulated class; criteria in Supplementary Table S6; dashed line, 0.05; only the CNN met every criterion in both artifact directions. (C) CNN-predicted classes per condition (groups of at least 15 patients). Source data: PLC-CECT [51,52].

**Table 4:** Acquisition and annotation facts of PLC-CECT by class (all 1,112 scans).

| **Characteristic** | **HCC (n = 94)** | **ICC (n = 99)** | **cHCC-CCA (n = 85)** |
|---|---|---|---|
| Patient numbers in the release | P0001–P0094 | P0095–P0193 | P0194–P0278 |
| Median slices: non-contrast / arterial / portal venous / delayed | 77 / 89.5 / 93 / 93.5 | 200 / 195 / 195 / 188 | 34 / 137 / 126 / 143 |
| Liver slices ÷ liver width, portal venous (median) | 0.31 | 0.70 | 0.44 |
| Liver slices ÷ liver width, non-contrast (median) | 0.25 | 0.70 | 0.13 |
| Share of slices containing liver, portal venous (median) | 0.94 | 0.97 | 0.98 |
| Non-contrast ÷ portal-venous slices (median) | 0.95 | 0.99 | 0.29 |
| Patients with three-channel files | 0 | 87 | 3 |
| Scans with an empty liver mask | 0 | 13 (4 patients) | 0 |
| Tumor share inside the liver mask, portal venous, median (IQR) | 0.964 (0.859–0.985) | 0.882 (0.371–0.969) | 0.965 (0.911–0.995) |
| Patients with < 50% / 0% of the tumor inside the liver mask | 7 / 2 | 28 / 11 | 4 / 1 |

Facts read directly from the released files; the slice-spacing interpretation follows the pre-specified anatomical rule, and the tumor share inside the liver mask was computed post hoc. Every file was stored as 8-bit integers with a 1 × 1 × 1 mm header spacing. Empty tumor masks occurred in two scans (one HCC non-contrast, one ICC arterial), and one cHCC-CCA delayed tumor mask lay on a different grid from its CT. IQR, interquartile range.

Post hoc, slice counts alone predicted the class (held-out macro-AUC 0.853, random forest 0.872; on MCT-LTDiag, 0.52; definitions in Supplementary Methods S5). Removing the non-contrast phase met the pre-specified criterion in all four models (Table 2), with the loss falling almost entirely on cHCC-CCA versus the rest (post hoc; Figure 5D); because the phase also carries diagnostic information, this is consistent with, but does not isolate, dependence on its artifact.

Post hoc, the released liver masks excluded part of the tumor more often in ICC (less than half inside in 28 ICC, 7 HCC, and 4 cHCC-CCA patients; Table 4), blanking it in both model inputs (Figure 2); retraining every model with the union of the liver and tumor masks changed no AUC-based conclusion (held-out CNN + radiomics 0.963; MCT-LTDiag 0.571, paired *p* = 0.83; Supplementary Table S2).

### 4.7 Counterfactual Test

In the counterfactual test (Figure 6), injecting the cHCC-CCA non-contrast artifact into HCC and ICC scans raised the CNN’s probability of cHCC-CCA by 0.25 (0.21–0.30), and repairing it in cHCC-CCA scans lowered it by 0.50 (0.42–0.58), while the matched smoothing controls moved it by 0.04 and 0.02. Each direction met every criterion when judged against its own control, as the implementation notes written before the run specified; the verdict coded before the run, which applied the smoothing limit to all conditions of a model at once, was ‘not interpretable’ for every model (Supplementary Table S6), so we report a strong response, not established reliance. A slab-averaged thick reconstruction confirmed the injection effect under the pre-specified rules (CNN +0.28, 0.24–0.33; control 0.04), and the response replicated with tumor tissue preserved (Supplementary Table S2); after equalized retraining a response remained (CNN +0.087, radiomics +0.195), so equalizing slice counts did not remove the cue of a thick reconstruction. Reliance on slice density is not claimed, because its smoothing controls exceeded 0.05, nor for radiomics, which reacted to resampling itself (Figure 6B). Post hoc, with the artifact repaired in every cHCC-CCA scan, the held-out macro-AUC fell from 0.952 to 0.889 for CNN + radiomics (−0.063, −0.106 to −0.029) and from 0.919 to 0.749 for the CNN, which recognized 1 instead of 12 of the 17 cHCC-CCA patients; the matched controls left both unchanged, but no control matched the interpolated, upsampled series, which the CNN never saw in training.

### 4.8 External Validation on MCT-LTDiag

On MCT-LTDiag (Table 5, Figure 7), the pre-specified primary model, CNN + radiomics, reached an HCC-versus-ICC AUC of 0.578 (0.500–0.657), at most marginally better than chance, against 0.947 for the same score on the held-out set; the first run, which excluded two patients whose masks lay on another grid contrary to the plan, gave 0.581 (0.503–0.660) on 201 patients. In the pre-specified paired comparisons (unadjusted), radiomics exceeded the CNN (+0.127, 0.004 to 0.246; Bonferroni-adjusted *p* = 0.11), the two CNNs did not differ (+0.003), and full fusion (0.690) exceeded CNN + radiomics (+0.112, 0.044 to 0.178), but sex alone reached 0.663, and within each sex the difference was not detectable and CNN + radiomics reached only 0.565 (post hoc, Supplementary Table S3), consistent with the different sex composition of the classes. CNN + radiomics recognized 2 of 100 ICC patients and called 97 of 203 patients cHCC-CCA (three-class accuracy 56/203, 0.28). Calibration failed for every model (Table 5), far more than on the 39 held-out HCC and ICC patients (post hoc; Figure 7B). The predicted classes followed the slice spacing: after 1 mm isotropic resampling, CNN + radiomics called 97 of 103 HCC and 93 of 100 ICC patients ICC, whereas the AUC changed little across the pre-specified variants (0.57–0.63; Supplementary Table S1).

**Figure 7:**
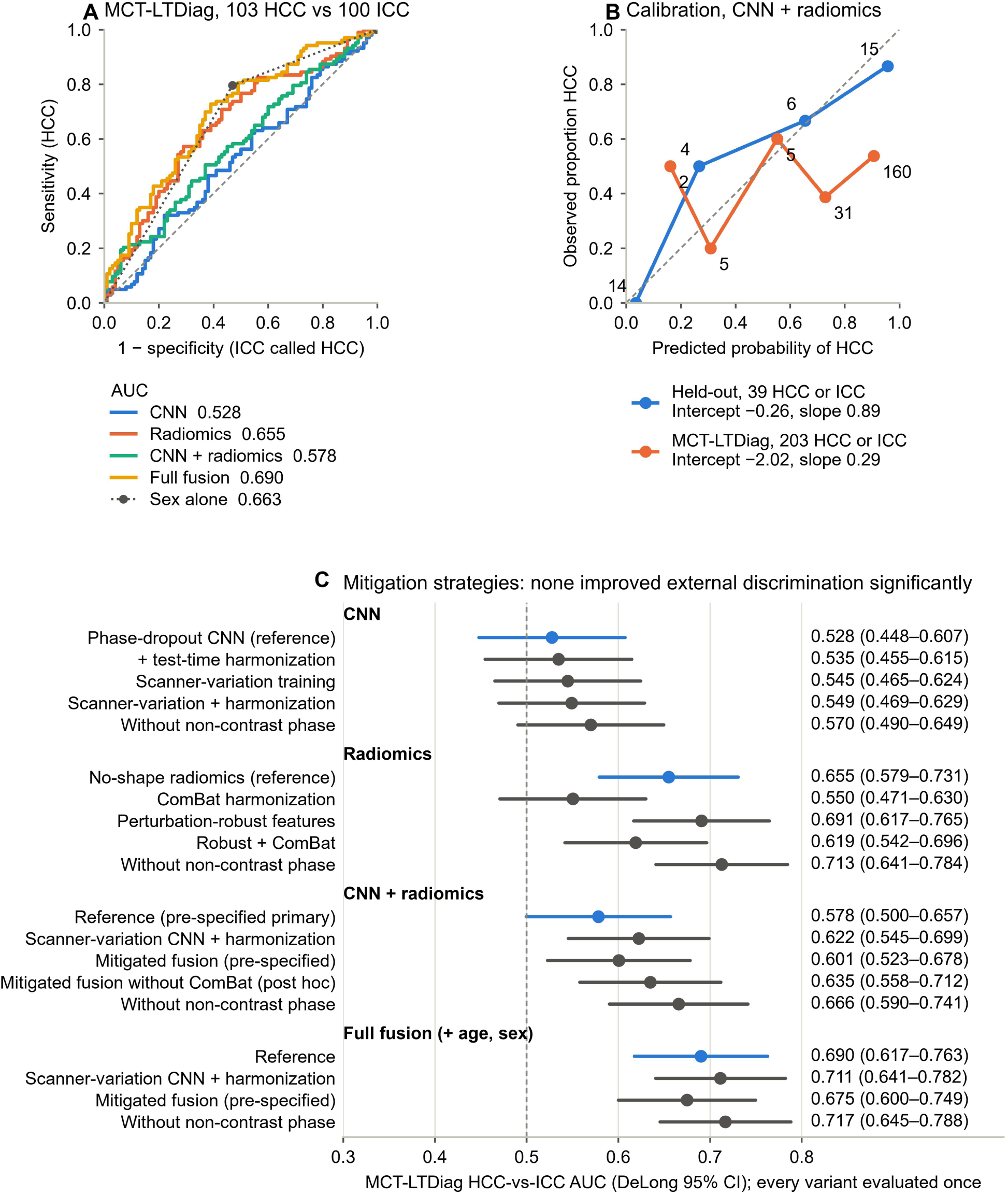
External validation on MCT-LTDiag (103 HCC, 100 ICC). (A) Receiver operating characteristic curves of the HCC-versus-ICC score p(HCC)/[p(HCC) + p(ICC)]. (B) Calibration of CNN + radiomics for this score on the 39 held-out HCC and ICC patients (post hoc) and on MCT-LTDiag, in bins of width 0.2 (numbers of patients); intercept, calibration-in-the-large; Brier score 0.10 held-out and 0.37 on MCT-LTDiag. (C) Reference models (blue) and 15 of the 26 mitigation comparisons of Supplementary Table S9 (DeLong 95% CI; smallest Benjamini–Hochberg-adjusted *p* among improvements 0.29). Source data: MCT-LTDiag [50] and PLC-CECT [51,52].

**Table 5:**
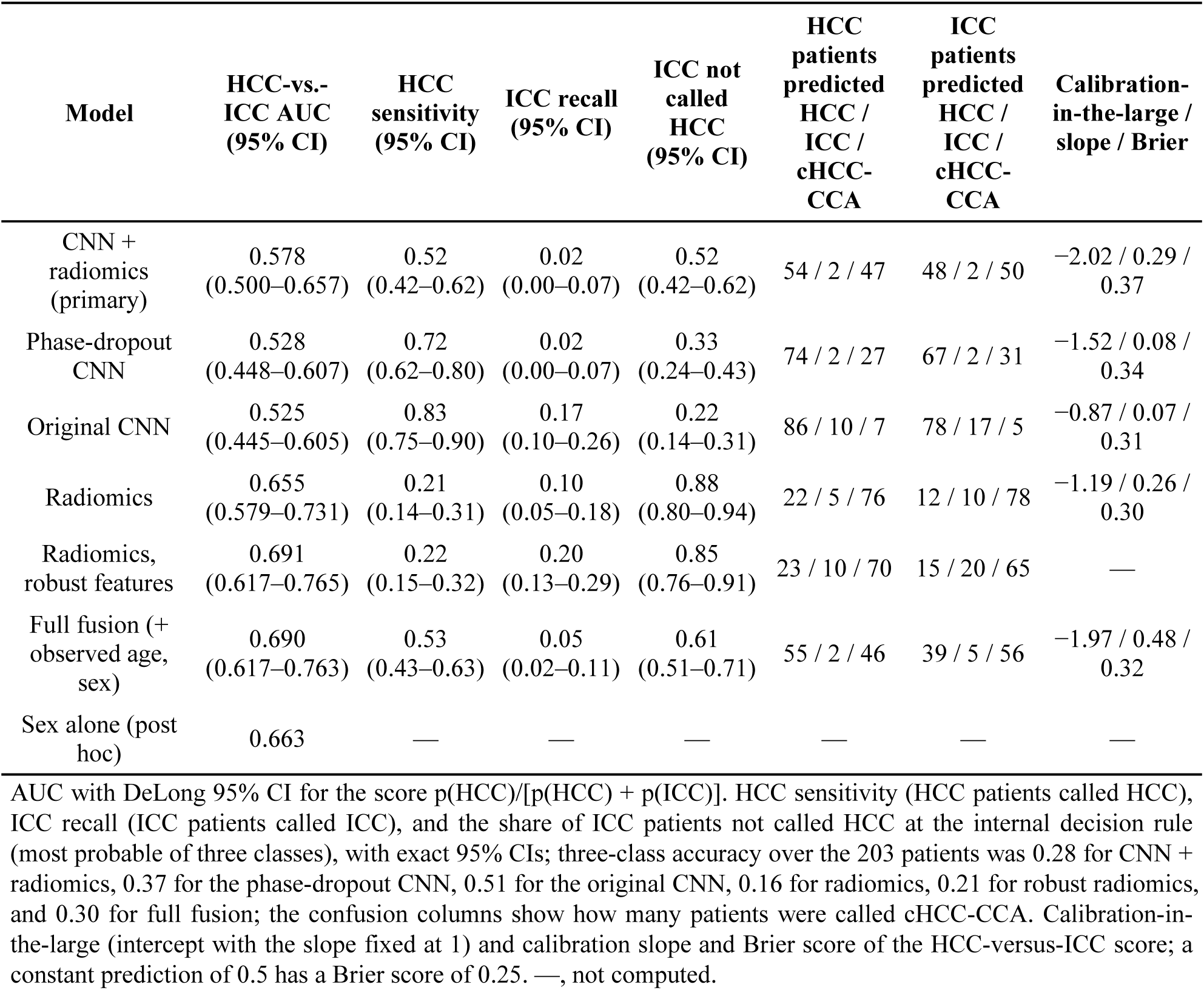
External validation on MCT-LTDiag (103 HCC, 100 ICC; frozen models).

No mitigation strategy improved external discrimination significantly (Figure 7C; Supplementary Table S9; smallest adjusted *p* among improvements 0.29): the CNN stayed near chance with every CNN mitigation (0.535–0.549), ComBat lowered radiomics to 0.550, perturbation-robust radiomics was nominally better (0.691 vs. 0.655), and the models without the non-contrast phase gave the highest values (radiomics 0.713, full fusion 0.717); all four were better without it (+0.027 to +0.087), not significantly, so the pre-specified reading that the artifact hindered transfer is not established.

### 4.9 Acquisition-Matched Tests

Equalized retraining at the development median worked as intended (class medians within 1.011-fold) but neither changed the internal performance of CNN + radiomics measurably (0.934 vs. 0.952; the CNN alone 0.873 vs. 0.919) nor improved external discrimination (0.510 vs. 0.578; radiomics 0.474 vs. 0.655, *p* < 0.001; Table 6 and Supplementary Table S5); it upsampled the 5 mm MCT-LTDiag scans about 3.8-fold.

**Table 6:** Acquisition-matched tests: CNN + radiomics with the internal scans at another slice spacing.

| **Pipeline** | **Internal HCC-vs.-ICC AUC (n = 39)** | **Internal macro-AUC (n = 56)** | **MCT-LTDiag AUC (95% CI)** | **Internal ICC patients called ICC (of 99)** | **MCT-LTDiag patients called ICC / cHCC-CCA (of 203)** |
|---|---|---|---|---|---|
| Main pipeline (unchanged scans) | 0.947 | 0.952 | 0.578 (0.500–0.657) | 89 | 4 / 97 |
| Frozen models, internal scans at MCT-LTDiag spacing | 0.795 | 0.735 | — | 15 | — |
| Frozen models, blur-only control | 0.932 | 0.887 | — | 92 | — |
| Retrained, slice density equalized at the development median | 0.921 | 0.934 | 0.510 (0.430–0.590) | 80 | 4 / 198 |
| Retrained, all scans at MCT-LTDiag spacing | 0.929 | 0.905 | 0.627 (0.550–0.703) | 63 | 10 / 191 |

MCT-LTDiag spacing: every scan slab-averaged to the median ratio of liver slices to liver width of MCT-LTDiag (0.117), which has 5 mm slices; blur-only control: the same averaging, then linear interpolation back to the original slice count. Internal values: held-out set, except the ICC calls, which count all 99 ICC patients (development patients out-of-fold). Out-of-fold HCC-versus-ICC AUC (n = 154): main pipeline 0.963, frozen models at MCT-LTDiag spacing 0.765, retrained at MCT-LTDiag spacing 0.878. Decisions by the most probable of three classes. The frozen rows were evaluated internally only; external inputs are unchanged by construction. —, not applicable.

Giving the internal scans the slice spacing of MCT-LTDiag (class medians then within 1.02-fold) lowered the held-out HCC-versus-ICC AUC of the frozen CNN + radiomics from 0.947, the best of six training seeds (mean 0.928), to 0.795 (−0.153, −0.274 to −0.050; Table 6 and Supplementary Table S7): the pre-specified reading is ‘part of the external loss’, with a drop equal to 41% of it (95% CI 12–88%; post hoc bootstrap over both cohorts), not a causal share; out of fold, the AUC fell from 0.963 to 0.765, 51% (post hoc; 33–75%) of the corresponding loss. Only 15 of 99 ICC patients were still called ICC, as externally, but HCC patients were not shifted to cHCC-CCA (76 of 94 still called HCC). The blur-only control changed the HCC-versus-ICC AUC little (0.932; −0.016, −0.068 to 0.026; the MCT-like scans reproduced 37% of the loss beyond it, post hoc) but lowered the three-class macro-AUC (0.887; −0.065) and the number of HCC patients called HCC (81 to 33 of 94); for the CNN alone it reproduced 18% of the external loss, and for radiomics nearly the whole MCT-like drop (−0.111 vs. −0.113), so blur and slice geometry are not separated.

Retraining every model at this spacing kept the held-out HCC-versus-ICC AUC of CNN + radiomics at 0.929 and its macro-AUC at 0.905 (vs. 0.952; −0.047, −0.103 to 0.002), but out of fold its HCC-versus-ICC AUC fell from 0.963 to 0.878, below all six seed retrainings (0.953–0.965), and the CNN alone fell on the held-out set (0.802 vs. 0.919; −0.117, −0.212 to −0.034), consistent with a CNN that depended on class-dependent acquisition (Supplementary Table S7). Externally, CNN + radiomics reached 0.627 (*p* = 0.30 against the main model). Like the models retrained with corrected masks or equalized slice density, it called nearly every MCT-LTDiag patient cHCC-CCA (191, 197, and 198 of 203): only the cHCC-CCA non-contrast scans were native thick reconstructions in training, like every MCT-LTDiag scan, and slab averaging left them almost unchanged (median factor 0.91); the retrained radiomics also still responded to an injected thick reconstruction (+0.10). The pre-specified readings of the retrainings, including that acquisition geometry is not the main cause of the external failure, are therefore inconclusive.

### 4.10 External HCC-TACE-Seg Stress-Test Outcomes

With the initial external pipeline, the CNNs recognized almost no HCC (0–5 of 89; Supplementary Table S10). Only the last correction, which kept the native 2.5 mm slices and applied the internal in-plane pixel size and crop rules, substantially changed their HCC recognition (main CNN: 86 of 89 called ICC before, 47 recognized after; CNN + radiomics 67). These rates do not show discrimination: on MCT-LTDiag the same CNN called 72% of HCC and 67% of ICC patients HCC. Radiomics recognized 84 of 89 although 64% of its selected feature cells in all 103 patients were imputed; fed only training-fold medians, it predicted cHCC-CCA for all 89, so the replacement values alone did not produce its HCC predictions (Supplementary Methods S2).

### 4.11 Attention and Phase Attribution

Gradient-weighted class activation maps (Grad-CAM) [73] of the main CNN (Figure 8; measures in Supplementary Methods S5) gave the tumor more than its share of the crop in held-out HCC and cHCC-CCA and in MCT-LTDiag (median enrichment in the portal-venous crop 1.23–1.44; not tested), but not in held-out ICC (0.69). The non-contrast channel received the largest share of |gradient × input| in held-out HCC and ICC (0.34) and the smallest in cHCC-CCA (0.18), but attribution magnitude does not measure reliance.

**Figure 8:**
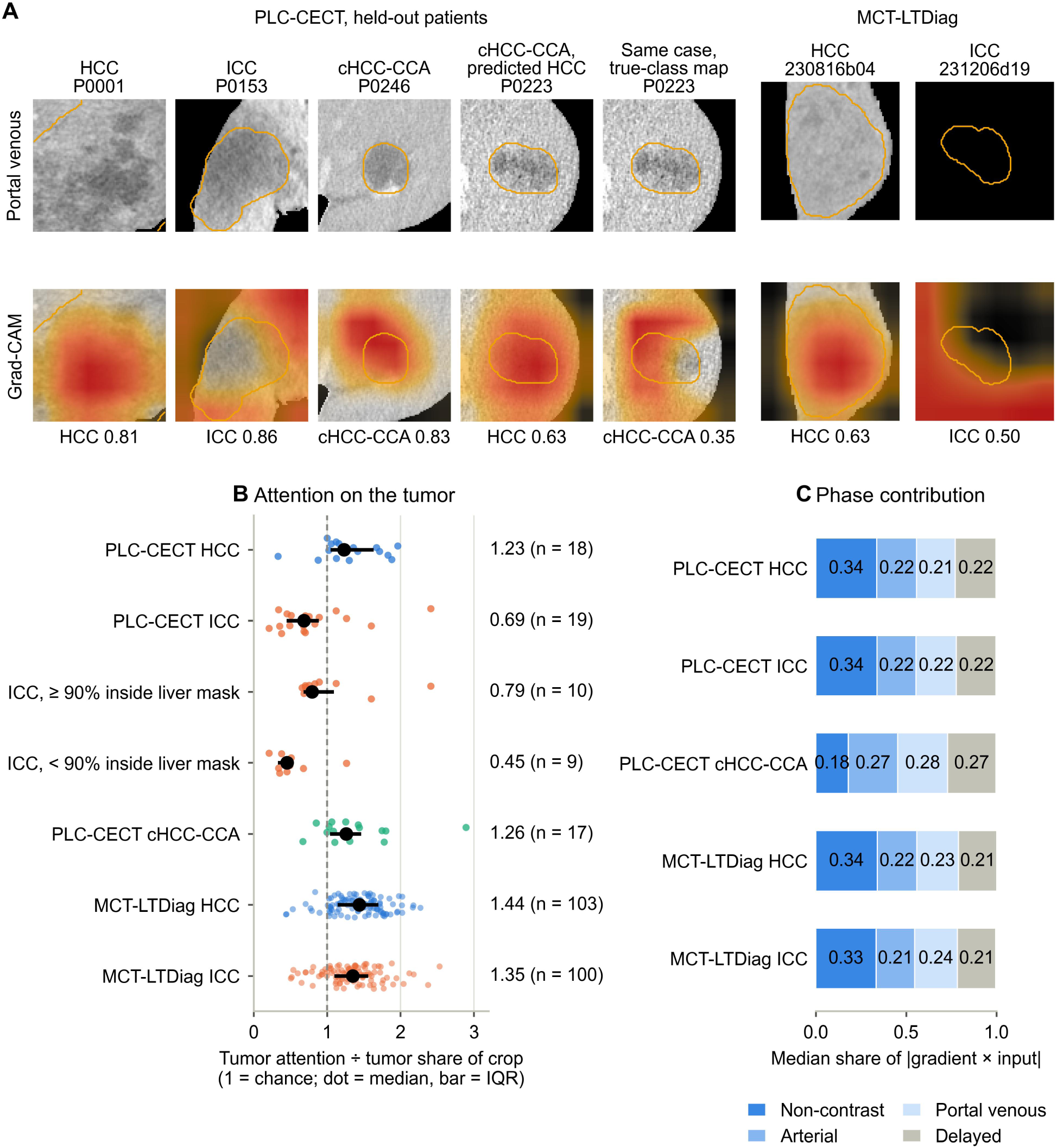
Grad-CAM of the main CNN. (A) Portal-venous crop (top) and Grad-CAM map (bottom; scaled to each map’s maximum) for rule-selected held-out and MCT-LTDiag patients (the correct case closest to the class median predicted probability, and one misclassified cHCC-CCA with the maps for the predicted and the true class); numbers give the class of the map and its predicted probability. In the MCT-LTDiag ICC example, 99% of the tumor lies outside the dataset’s liver mask, so the input is blank at the tumor. (B) Attention enrichment (share of the map inside the tumor divided by the tumor’s share of the crop; portal-venous crop) for held-out patients without black crops and all MCT-LTDiag patients; the ICC split by tumor share inside the liver mask is post hoc. (C) Median share of |gradient × input| per phase channel. Source data: PLC-CECT [51,52] and MCT-LTDiag [50].

## 5 Discussion

### 5.1 Principal Findings

CNN + radiomics reached a held-out macro-AUC of 0.952 (0.947 averaged over training seeds) without an established fusion gain, and age and sex added no measurable discrimination. The CNN responds strongly to a class-specific acquisition artifact of PLC-CECT by the per-condition reading of the pre-specified test, and the models did not transfer to a cohort whose slice spacing did not differ by class, where acquisition plausibly contributes to the failure by an amount the tests cannot determine.

### 5.2 Comparison with a Same-Dataset Study and Dataset Shortcuts

The other published three-class study on PLC-CECT (Table 7) [53] reported a nested cross-validated AUC (0.953) close to ours, and its finding that background-liver features alone approached full-model performance is consistent with—though not proof of—the class-dependent acquisition documented here, because background-liver attenuation and texture reflect acquisition as well as disease. The artifacts appear to arise from how PLC-CECT was assembled and released, in class-specific batches with the slice spacing removed, and models exploit such shortcuts when they help [13,15]. HCC and ICC remained separable at one coarse spacing (held-out 0.929), so internal discrimination does not rest on slice spacing alone, but the shares of tumor and acquisition signal remain unknown. The components used here are standard; the contribution is the evidence on dataset artifacts, fusion, and transport, not a new architecture or benchmark.

**Table 7:** Comparison with the other published three-class study on PLC-CECT.

| **Aspect** | **Arı (2026) [53]** | **This study** |
|---|---|---|
| Data | PLC-CECT, 278 patients (94 HCC, 99 ICC, 85 cHCC-CCA), four phases | Same 278 patients |
| Features and model | 373 radiomic features from intratumoral, peritumoral, boundary, and background-liver regions; XGBoost with SHAP-based selection | Three-dimensional CNN with phase dropout; 372 intratumoral non-shape radiomic features with LightGBM; logistic late fusion |
| Internal validation | Nested cross-validation | 56-patient held-out set; five repeats of five-fold cross-validation |
| Reported internal performance | Nested cross-validated AUC 0.953 ± 0.030; out-of-fold macro-AUC 0.948 | CNN + radiomics: held-out macro-AUC 0.952 (0.906–0.985); repeated cross-validation 0.942 ± 0.011 |
| External validation | None | MCT-LTDiag, HCC vs. ICC: AUC 0.578 (0.500–0.657); HCC-TACE-Seg stress test |
| Acquisition audit | Not reported | Census of 1,112 scans; counterfactual and acquisition-matched tests |
| Notable finding | Background-liver features alone approached full-model performance | Acquisition confounded with class; the CNN responds strongly to the non-contrast artifact; the external slice spacing plausibly contributes to the external failure |

Values as reported. The studies differ in features, models, and validation design, so the table documents context, not a ranking. SHAP, Shapley additive explanations.

### 5.3 Multimodal Synergy and Explainability

The internal gain of combining CNN and radiomics did not survive transfer, where CNN + radiomics was below radiomics alone, and the external advantage of full fusion was not detectable within either sex, so an imaging-only counterpart should be reported alongside any fusion with demographic variables.

### 5.4 Domain Shift and Fixed-Phase Architecture Fragility

On MCT-LTDiag, all four phases were present, orientation and pixel size were matched, and no feature had to be imputed, yet the CNNs were near chance. Acquisition plausibly contributes: MCT-LTDiag scans resemble the thick cHCC-CCA non-contrast scans in slice spacing, the predicted classes followed the spacing, and giving the internal scans this spacing lowered their AUC by an imprecise part of the external loss and removed most ICC predictions. Retraining did not settle its size, because the retrained models kept class-linked processing differences (Section 4.9). The rest of the gap may reflect scanner, protocol, segmentation, and population differences, and acquisition differences that slab averaging does not remove; the MCT-LTDiag images do carry diagnostic information for a related task (about 0.86 for HCC in a four-class task [50]).

Radiomics kept a modest external signal, nominally more with perturbation-robust features, whereas ComBat lowered it: estimated on two sites with different disease mixes and without covariates, harmonization can remove disease signal along with site effects. The CNN trained with phase dropout avoided the internal missing-phase failure of the original CNN (Section 4.5).

### 5.5 Imputation Controls and Clinical Implications

On HCC-TACE-Seg, the medians-only control showed that the replacement values alone did not produce the radiomics HCC predictions, but it cannot exclude that imputed values shaped them together with measured ones: on MCT-LTDiag, where nothing was imputed, radiomics called only 22 of 103 HCC patients HCC. External radiomics reports should therefore disclose feature overlap, imputation policy, and the proportion of substituted cells.

None of the models is ready for clinical use: internal performance partly reflects dataset artifacts, external discrimination was near chance for the CNNs and modest for radiomics, and cHCC-CCA could not be validated externally. Internal metrics cannot reveal dataset shortcuts, whereas a file-level audit, direct counterfactual tests, and acquisition-matched tests can.

### 5.6 Limitations and Future Directions

The study has several limitations. Development data came from one institution, and the true slice spacing of PLC-CECT is unknown; our estimate is anatomical, although it held on MCT-LTDiag. Phases were independently centered without registration, fixed 96³ crops truncated some lesions, and texture features were computed on a voxel grid of unknown, class-dependent spacing. Thickening removes detail as well as the shortcut, and no retraining removed every class-linked processing difference, so the acquisition-matched tests probe rather than isolate the contribution of slice spacing. Statistical power was limited by the 56 held-out patients, and the saved models were the most favorable of six training seeds (Section 4.2). The HCC-versus-ICC score ignores the cHCC-CCA output, which dominated the external predictions, so external AUCs and decisions can diverge. External validation covers only HCC versus ICC, because we found no public external cohort with cHCC-CCA and our requests for such data had not been answered at the time of writing. Future work should test models trained on data whose acquisition does not differ by class.

## 6 Conclusions

The phase-dropout CNN combined with non-shape radiomics reached a held-out macro-AUC of 0.952 (95% CI, 0.906–0.985; 0.947 ± 0.003 over training seeds) without multiplicity-adjusted superiority over the imaging comparators; age and sex added no measurable discrimination. This internal performance partly reflects class-dependent acquisition artifacts of the dataset: the CNN responds strongly to a non-contrast artifact, and repairing it lowered the held-out macro-AUC to 0.889 (post hoc); models retrained with slice density equalized kept the internal performance of CNN + radiomics (0.934) but still responded to a thick reconstruction.

On an HCC-versus-ICC cohort from another hospital, the primary model reached an AUC of only 0.578. Giving the internal scans that cohort’s slice spacing reproduced an uncertain part of this loss, and neither mitigation strategies nor retraining improved it significantly; the models are not suitable for clinical use, and studies using PLC-CECT should audit acquisition by class.

## Data Availability

All data used in this study are publicly available from their original providers: PLC-CECT (Science Data Bank, doi:10.57760/sciencedb.12207), MCT-LTDiag (Harvard Dataverse, doi:10.7910/DVN/S3RW15) and HCC-TACE-Seg (The Cancer Imaging Archive, doi:10.7937/TCIA.5FNA-0924). The analysis code, dated analysis plans and aggregate results are available at https://github.com/hamzaelmassaoudy/multimodal-liver-tumor-classification (release v2.4.2, commit 98c3fa7, corresponds to this manuscript).

https://doi.org/10.57760/sciencedb.12207

https://doi.org/10.7910/DVN/S3RW15

https://doi.org/10.7937/TCIA.5FNA-0924

https://github.com/hamzaelmassaoudy/multimodal-liver-tumor-classification/tree/v2.4.2

## Acknowledgement

The authors acknowledge the investigators and institutions responsible for creating and publicly releasing the PLC-CECT, MCT-LTDiag, and HCC-TACE-Seg datasets used in this study, and the open-source software communities supporting the computational tools used in the analysis. During the preparation of the original manuscript, the authors used OpenAI ChatGPT for language refinement, manuscript organization, and the schematic Figures 1, 2, and 4; these figures were replaced in the revision. During the revision, the authors used Anthropic Claude to assist with analysis code, figure code, and the drafting and editing of text; the revised figures were drawn with matplotlib from that code, and no generative image tool was used; all analyses were run by the authors, and the reported numbers were checked against the saved run outputs. The authors subsequently reviewed and revised the relevant content and accept full responsibility for the article.

## Funding Statement

The authors received no specific funding for this study. All research-related expenses, including computational and cloud-computing costs, were personally covered by Wen Xuezhi and Hamza El Massaoudy.

## Author Contributions

The authors confirm contribution to the paper as follows: conceptualization, Hamza El Massaoudy and Wen Xuezhi; methodology, Hamza El Massaoudy; software, Hamza El Massaoudy; validation, Hamza El Massaoudy; formal analysis, Hamza El Massaoudy; investigation, Hamza El Massaoudy; resources, Hamza El Massaoudy; data curation, Hamza El Massaoudy; writing original draft preparation, Hamza El Massaoudy; writing review and editing, Hamza El Massaoudy and Wen Xuezhi; visualization, Hamza El Massaoudy; supervision, Wen Xuezhi; project administration, Hamza El Massaoudy. All authors reviewed the results and approved the final version of the manuscript.

## Availability of Data and Materials

This study used publicly available data from the PLC-CECT (Science Data Bank, doi:10.57760/sciencedb.12207), MCT-LTDiag (Harvard Dataverse, doi:10.7910/DVN/S3RW15), and HCC-TACE-Seg (The Cancer Imaging Archive, doi:10.7937/TCIA.5FNA-0924) collections. The source datasets are available from their original providers. The sanitized analysis code, revision notebooks, dated analysis plans, configuration examples, aggregate result summaries, and reproducibility documentation are available in the public project repository: https://github.com/hamzaelmassaoudy/multimodal-liver-tumor-classification; release v2.4.2 (commit 98c3fa7) corresponds to this manuscript, and its documentation describes how to check the reported results and rerun the analyses. Patient-level derived files and trained model weights are not distributed publicly and may be obtained from the corresponding author upon reasonable request.

## Ethics Approval

This study was a secondary analysis of de-identified, publicly available datasets and required no additional institutional review. The PLC-CECT source study reported ethics approval (No. 2022SA11) with informed consent waived; ethics and consent procedures for MCT-LTDiag and HCC-TACE-Seg were reported by the original dataset investigators.

## Conflicts of Interest

The authors declare that they have no conflicts of interest to report regarding the present study.

## Supplementary Materials

The supplementary material is available online with this article: Supplementary Methods S1–S8 and Supplementary Tables S1–S12.

## Notes

### Competing Interest Statement

The authors have declared no competing interest.

### Author Declarations

PLC-CECT, Science Data Bank: https://doi.org/10.57760/sciencedb.12207 MCT-LTDiag, Harvard Dataverse: https://doi.org/10.7910/DVN/S3RW15 HCC-TACE-Seg, The Cancer Imaging Archive: https://doi.org/10.7937/TCIA.5FNA-0924

