## Supplementary Material (Supplementary Methods S1-S8 and Tables S1-S12) for "Multimodal Classification of Primary Liver Tumors on Multiphase CT: Internal Performance, Acquisition Artifacts, and Limited External Transportability"

**First Author:** Wen Xuezhi. Email: ww_pub@163.com

***Corresponding Author:** Hamza El Massaoudy. Email: elmassaoudy.hamza@gmail.com


---

#### Supplementary Methods

This file accompanies the revised manuscript. The Supplementary Methods give the details summarized in Sections 3.3–3.11 of the manuscript, and Tables S1–S12 give additional results. Values were read directly from the saved run outputs; the analysis code is public (Availability of Data and Materials in the manuscript).

##### *S1 HCC-TACE-Seg phase assignment, quality control, and tumor-mask selection*

Conversion. All 677 series were downloaded from TCIA, verified by SHA-256 hashes, and converted to phase-specific Neuroimaging Informatics Technology Initiative (NIfTI) volumes with SimpleITK. Phase assignment. Rule-based SeriesDescription and protocol metadata assigned Plain, Arterial, Portal venous, or Delayed labels. When portal venous imaging was not identified, the segmentation-referenced CT series was assigned to the portal-venous model input (C2), and the fallback was recorded.

Density quality control. Tumor-mask Hounsfield unit (HU) summaries were classified as liver-range, suspect, lung/air, bone/contrast, or bimodal using pre-specified mean and percentile thresholds. Of 105 patients, 103 were classified as liver-range and retained; one suspect and one bimodal case were excluded. Model inputs. Each patient has two CT studies (one has three), and the segmentation is on a series of the earlier one. The segmentation-referenced series filled the portal-venous channel in all 103 patients, as a fallback in 102 because no series was identified as portal venous, and a second channel in 19. The phase-assignment rules of the initial pipeline, which the revision kept, took the non-contrast input from a later study in 51 of 96 patients and the arterial input in 28 of 59; these inputs come from another examination than the segmentation, which is one more reason to read HCC-TACE-Seg only as a stress test. By the DICOM slice thickness, the portal-venous inputs had 2.5 mm slices in 100 of 103 patients (3 mm in one, 5 mm in two), the arterial inputs 2.5 mm in 57 of 59, and the non-contrast inputs 2.5 mm in 69, 5 mm in 16, and 10 mm in 11 of 96. Fourteen patients whose inputs came from series containing two interleaved scans (every slice position present at least 1.9 times) were excluded from the primary analysis by a rule written in the plan of the repaired evaluation, before it was run.

Tumor-mask selection. DICOM-SEG objects sometimes contained tumor, liver, or other anatomical segments. SegmentSequence labels were screened with predefined tumor inclusion terms and organ or vessel exclusion terms. Explicit tumor labels overrode conflicting exclusions, and a fallback was used only when exactly one non-excluded segment remained. The resulting tumor masks were used for cropping and radiomics, while liver-labeled segments were retained separately for liver masking.

##### *S2 External preprocessing*

For MCT-LTDiag, preprocessing followed rules fixed before any model saw the data: each scan was put in the anatomical orientation of the training arrays (decided per scan from the liver mask and the spine on the non-contrast scan; the decision agreed with the image header in 202 of 203 scans), resampled in-plane to 0.78 mm (the nominal internal pixel size) with the slices kept, clipped to −200…200 HU and rescaled to 0–255, multiplied by the liver mask, and cropped once around the portal-venous tumor centroid. Pre-specified sensitivity analyses used no resampling, 1 mm isotropic resampling, the reversed slice direction, and the axis handling of the initial external pipeline (Table S1). For HCC-TACE-Seg, the same rules were applied with the orientation taken from the image headers. The initial HCC-TACE-Seg pipeline instead used an intensity window of −25…125 HU and 1 mm isotropic resampling and passed volumes to the CNN with the slice axis and an in-plane axis swapped; Table S10 reports HCC sensitivity and the predicted classes after each correction in turn. The initial HCC-TACE-Seg adapter differed from the internal workflow in source conversion, resampling, crop construction, phase availability, segmentation, and radiomics feature availability. Missing phases were zero-filled, and age and sex came from the collection's clinical file. The external analyses were run in this order, each planned before it was run: HCC-TACE-Seg intensity correction, primary MCT-LTDiag evaluation, HCC-TACE-Seg geometry corrections, mitigation and robustness variants, and, after the dataset audit, corrected masks, equalized retraining, and the acquisition-matched tests. The primary MCT-LTDiag evaluation first excluded two HCC patients whose masks lay on another grid, contrary to the plan (CNN + radiomics 0.581 (0.503–0.660) on 201 patients); the evaluation of all 203 patients, with these masks resampled as the plan required, is the plan-conforming result. Imputed radiomic cells in HCC-TACE-Seg: across the five fold models (30 selected features each) and the 103 patients, 9,880 of 15,450 selected-feature cells (64%) were filled with training-fold medians, namely every delayed-phase cell (50% of the imputed cells), 97% of the non-contrast cells (38%), and 69% of the arterial cells (11%); the portal-venous cells were complete. Because the tumor mask was drawn on one series, a phase could be measured only where its series shared that series' grid (non-contrast in 3 patients, arterial in 32).

##### *S3 CNN training and radiomic features*

Training augmentation used random in-plane flips with probability 0.5 per axis and intensity jitter with probability 0.5 (scale 0.9–1.1; shift −0.1 to 0.1). The same spatial flip was applied to all multiphase channels to avoid additional channel inconsistency, while intensity jitter remained independent. No augmentation was applied during validation or held-out evaluation.

Radiomic features. Using the cached 0–255 images, the extractor computed 107 original-image features per phase across shape, first-order, gray-level co-occurrence matrix (GLCM), gray-level run-length matrix (GLRLM), gray-level size-zone matrix (GLSZM), gray-level dependence matrix (GLDM), and neighboring gray-tone difference matrix (NGTDM) classes. Because some lesions extended beyond the cube, the branch represents crop-restricted rather than guaranteed whole-tumor radiomics. During extraction, NumPy arrays were converted to SimpleITK images without restoring physical metadata, so unit spacing was used. Correlation pruning used temporary median imputation. The LightGBM classifier used 300 estimators, learning rate 0.05, maximum depth 4, 15 leaves, minimum child samples 5, balanced class weighting, L1 and L2 regularization of 0.1, and no early stopping.

##### *S4 Variants for robustness and mitigation*

Each variant was evaluated once, next to the main models, which remained primary regardless of the results (the methods are cited in Section 3.8 of the manuscript):

1. No non-contrast phase: a CNN with the non-contrast channel always set to zero, radiomics without non-contrast features, and refitted fusions.
2. Adaptive cropping: a cube with side max(96, 1.2 × the largest tumor extent) around the same center, resampled to $96^3$, with the CNN retrained under the same protocol.
3. Scanner-variation training: random blur, noise, gamma, in-plane resolution loss, slice-thickness blur, and intensity scaling during CNN training, a form of domain randomization.
4. Test-time harmonization: histogram matching of each external crop to the pooled internal development distribution.
5. ComBat (reference-batch neuroCombat): the radiomic features of all 203 MCT-LTDiag patients were mapped onto the internal development features, which served as the reference batch and stayed unchanged, without labels or covariates; the frozen radiomics models were then applied. The

location and scale adjustments were thus estimated from the unlabeled external features, which makes ComBat the only mitigation that estimated parameters from an external cohort (the acquisition-matched tests of S8 took their target slice spacing from the unlabeled MCT-LTDiag scans and their decision threshold, midway between the internal and the external AUC, from the labeled external result); no predictive model was refitted. ComBat was not applied to HCC-TACE-Seg.

6. Perturbation-robust radiomics: features with an intraclass correlation coefficient of at least 0.90 under five small perturbations (shift, rotation, noise, mask erosion, and mask dilation), with the radiomics model retrained on them.
7. A mitigated fusion pre-specified as the combination of scanner-variation training, ComBat, and robust features, plus a post hoc version without ComBat.

##### *S5 Dataset audit and counterfactual test*

Census. For all 1,112 PLC-CECT scans (278 patients × 4 phases) we recorded, directly from the released files, the array shape, number of slices, storage format (single- or three-channel), data type, header spacing, intensity range, and empty or misaligned masks. Post hoc, we also computed the share of each tumor mask lying inside the released liver mask. Three-channel files occurred in 87 ICC patients (348 files) and 3 cHCC-CCA patients (12 files), none in HCC; the channels were identical in 77% of the ICC files and in all cHCC-CCA files, and in no file did they differ inside the liver mask or the tumor mask. Because the channels are averaged and the CT is multiplied by the liver mask, the model inputs do not depend on the storage format.

Slice spacing or scan range. Because the height-to-width proportions of the liver are similar between patients, the ratio of liver-containing slices to the maximal in-plane liver width estimates the ratio of in-plane pixel size to slice spacing. The rule, fixed before the census but after slice-count differences had been noticed, was that class medians of this ratio differing by more than 1.5-fold, with a similar share of slices containing liver (max/min $\leq$ 1.25), indicate different slice spacing, and that a similar ratio with different slice counts indicates different scan range. The estimator was checked on MCT-LTDiag, where every scan has 5 mm slices: the class medians of the ratio were 0.1167 for HCC and 0.1190 for ICC (1.02-fold). Slice-count-only analyses (post hoc): standardized multinomial logistic regression and a random forest (300 trees, minimum leaf size 5) on the logarithms of the four phase slice counts, fitted on the development set and evaluated on the held-out set; "ambiguous slice counts" are the HCC and ICC development patients whose out-of-fold slice-count probability lies between its 25th and 75th percentiles ($n = 76$); within this subset the slice-count score itself still separated HCC from ICC (out-of-fold AUC 0.855), so the subset does not remove the slice-count signal; on MCT-LTDiag, the AUC of the slice count alone.

Counterfactual test. To test whether a model uses slice density, we changed only the number of slices of each internal scan by linear resampling along the slice axis (masks resampled linearly and thresholded at 0.5), rebuilt the crops exactly as in training, and predicted with the frozen models (development patients with their own out-of-fold model, held-out patients with the ensemble). Four conditions were tested: HCC scans resampled to ICC-like density (× 195/93) and ICC scans to HCC-like density (× 93/195), and the cHCC-CCA non-contrast artifact injected into HCC and ICC scans (non-contrast slices set to 0.29 × the portal-venous count) and repaired in cHCC-CCA scans (non-contrast resampled to the portal-venous count). Each condition was compared with a matched smoothing control—the same resampling down and back to the original count—which separates geometry from interpolation blur. The outcome was the mean paired shift of p(ICC) − p(HCC) for slice density and of p(cHCC-CCA) for the artifact, with patient-level bootstrap 95% confidence intervals (CIs). Reliance was to be claimed only if both directions moved toward the simulated class with CIs excluding zero and mean shifts of at least 0.05, and if the smoothing control moved the score by less than 0.05 on average.

Written plan, implementation notes, and coded verdict. The analysis plan stated the thresholds above and that the smoothing control must itself move the probabilities by less than 0.05 on average, "otherwise the geometry conditions are not interpretable"; it did not say whether this applies per condition or to all conditions of a model together. The implementation notes, written before the run, specified that each condition is compared with its own matched smoothing control. The notebook, also written before the run, applied the requirement to all four conditions of a model at once. Table S6 reports every condition under both readings, together with two replications in retrained pipelines.

Attention. For the main CNN we computed Grad-CAM at the last residual block, upsampled to $96^3$, normalized, and averaged over the five fold models, for the held-out patients and MCT-LTDiag. Two measures were pre-specified: the share of the map inside the tumor mask divided by the tumor's share of the crop (enrichment; 1 = chance), and the share of $|\text{gradient} \times \text{input}|$ in each phase channel. Because the phases are merged in the first layer, Grad-CAM cannot show cross-phase correspondence. Example patients were the correct case closest to the class median predicted probability and one misclassified case.

#### ***S6 Equalized retraining***

Before cropping, every scan was resampled linearly along the slice axis (masks resampled linearly and thresholded at 0.5) by the factor $R \div r$, where $r$ is the scan's ratio of liver-containing slices to maximal in-plane liver width and $R = 0.447$ is the median ratio of the 222 development patients' portal-venous scans (no labels used). A scan with an empty liver mask used the same patient's portal-venous ratio, and the factor was 1 if that mask was empty too. For MCT-LTDiag, the same rule was applied after the primary preprocessing (in-plane 0.78 mm, slices kept), with the ratio from the portal-venous liver mask and one factor for all phases, because the phases are registered. Everything else followed the main pipeline: liver-only masking and $96^3$ crops around the tumor centroid; the phase-dropout CNN protocol with the same folds, seeds, and inner validation split; radiomic features re-extracted with the same settings and no shape features; and refitted meta-learners. Nothing was tuned.

Before training, the pipeline verified that crops rebuilt without equalization equaled the saved crops (278 of 278 patients), that the recomputed ratios equaled the audit values, that the radiomics recipe reproduced the saved predictions, and that the MCT-LTDiag crops equaled the saved ones (203 of 203). The residual-artifact test resampled the non-contrast scan before equalization (to 0.29 × the portal-venous slice count in HCC and ICC; to the portal-venous count in cHCC-CCA) and compared each model's p(cHCC-CCA) with that of the unaltered equalized scan. No smoothing control was used; because the injected and the unaltered scans then have the same number of slices, this test measures the response to the blur of the down-and-up resampling rather than to slice geometry. Decision rules fixed before the run: equalization was successful if the class medians of the ratio differed at most 1.25-fold in every phase; an internal change was to be claimed only if the bootstrap CI of the held-out difference excluded zero; an external improvement only if the paired DeLong $p$ was below 0.05; and a residual response only if the injection met the thresholds of the counterfactual test. Results are in Table S5.

#### ***S7 Fully nested stacking***

For each of the five repeats of five-fold cross-validation and each outer fold $k$, an inner stratified four-fold cross-validation of the outer-training patients (about 178; seed $1000 + 10 \times \text{repeat} + k$) retrained the phase-dropout CNN (main protocol, including its inner checkpoint split) and the radiomics model on the inner-training patients and predicted the inner-validation patients. The CNN + radiomics and full-fusion meta-learners were fitted on these inner out-of-fold predictions and applied to fold $k$'s outer base predictions, which came from base models trained on all outer-training patients; this required 100 additional CNN trainings. Optimism was the pooled non-nested minus the pooled nested out-of-fold macro-AUC of each repeat. The radiomics recipe on the outer folds and the non-nested fusions reproduced the saved repeated cross-validation predictions (largest difference $1.1 \times 10^{-16}$). The plan, including the reporting rules, was fixed before the run.

#### ***S8 Acquisition-matched tests and training-seed variability***

Slab averaging. To give an internal scan a coarser slice spacing, the number of slices was reduced by the factor $R \div r$, where $r$ is the scan's ratio of liver-containing slices to maximal in-plane liver width and $R = 0.117$ is the median ratio of the 203 MCT-LTDiag patients (portal-venous liver masks, primary geometry). Each new slice was the overlap-weighted mean of the original slices it covers, as in a thick reconstruction; masks were averaged the same way and thresholded at 0.5. A scan was only thickened, never thinned, so scans already coarser than R were left unchanged; a scan with an empty liver mask used the same patient's portal-venous ratio, and stayed unchanged if that mask was empty too (12 of 1,112 scans). Crops were then rebuilt exactly as in training. Because the physical slice spacing of PLC-CECT is unknown, the internal scans were matched to MCT-LTDiag by this anatomical ratio, not to a known physical 5 mm spacing.

Frozen models. The main CNN, radiomics model, and CNN + radiomics predicted the slab-averaged scans (development patients with their own fold model, held-out patients with the five-model ensemble). Conditions: unchanged scans, which reproduced the saved crops (278 of 278) and predictions (largest difference $1.2 \times 10^{-4}$); MCT-like spacing in every phase; a blur-only control, averaged and then interpolated back to the original slice count; and, in HCC and ICC, a thick non-contrast reconstruction (slab averaging to 0.29 × the portal-venous slice count) with its matched control. The primary outcome and its reading were fixed before the run (Section 3.9 of the manuscript); the paired bootstrap used 2,000 resamples with seed 42.

Retrained models. The equalized-retraining pipeline (S6) was repeated with $R = 0.117$ and slab averaging for thickening (linear interpolation where a scan had to be thinned, as for most MCT-LTDiag scans, whose factors are close to 1); folds, seeds, and settings were unchanged, and nothing was tuned. The same gates passed, and the recomputed MCT-LTDiag median ratio equaled R. Rules fixed before the run: an internal change only if the held-out bootstrap CI excluded zero; an external improvement only if the paired DeLong $p$ was below 0.05 with a higher AUC; readings "acquisition geometry is not the main cause of the external failure" if neither held, "acquisition mismatch contributed" if the external AUC improved, and "internal discrimination depended on class-dependent acquisition" if internal performance fell.

Training seeds. The main CNN was retrained with the main protocol, the same folds, and the same inner validation splits, changing only the training seed (initialization, data order, augmentation, and dropout draws), offset per fold by +1000 and +2000 (the plan) and by +3000, +4000, and +5000 (added before the run, for the standard deviation); seed 42 was also retrained once, with the training code of the revision (which, unlike the original run, seeds the data-loader workers and does not use cuDNN autotuning), to measure retraining variation with the same seed. The CNN + radiomics and full-fusion meta-learners were refitted on each seed's out-of-fold probabilities. The saved main models reproduced their predictions, and the meta-learner code reproduced the saved fusions. Results are in Tables S7 and S8. In the code release, the frozen-model test, the retraining, and the training seeds are notebooks 31, 32, and 33.

### Supplementary Tables

**Table S1:** MCT-LTDiag: pre-specified preprocessing variants (frozen models; HCC-versus-ICC AUC).

| Preprocessing | HCC / ICC | CNN | Radiomics | CNN + radiomics | Full fusion | CNN + radiomics: HCC patients; ICC patients called HCC/ICC/cHCC-CCA |
| --- | --- | --- | --- | --- | --- | --- |
| Primary: in-plane 0.78 mm, slices kept | 103 / 100 | 0.528 (0.448–0.607) | 0.655 (0.579–0.731) | 0.578 (0.500–0.657) | 0.690 (0.617–0.763) | 54/2/47; 48/2/50 |
| Primary, without the 23 previously treated patients | 96 / 84 | 0.543 (0.458–0.628) | 0.661 (0.581–0.741) | 0.605 (0.522–0.687) | 0.702 (0.626–0.778) | 52/1/43; 37/2/45 |
| No resampling (native spacing) | 103 / 100 | 0.538 (0.459–0.618) | 0.637 (0.560–0.713) | 0.570 (0.491–0.649) | 0.686 (0.612–0.759) | 57/2/44; 48/2/50 |
| 1 mm isotropic resampling | 103 / 100 | 0.538 (0.458–0.618) | 0.603 (0.526–0.681) | 0.627 (0.550–0.703) | 0.712 (0.641–0.784) | 0/97/6; 1/93/6 |
| Reversed slice direction | 103 / 100 | 0.500 (0.420–0.580) | 0.655 (0.579–0.731) | 0.586 (0.508–0.664) | 0.700 (0.628–0.772) | 71/2/30; 55/3/42 |
| Axis handling of the initial external pipeline | 103 / 100 | 0.522 (0.442–0.602) | 0.605 (0.528–0.683) | 0.597 (0.519–0.675) | 0.691 (0.620–0.763) | 4/97/2; 0/100/0 |

AUC of the score $p(HCC)/[p(HCC) + p(ICC)]$ with DeLong 95% CI; main CNN with phase dropout and radiomics without shape features. The primary setting is the one in Table 5. Predicted classes at the internal decision rule (most probable of three classes): the AUCs are similar across settings, but the predicted class follows the slice spacing; with 1 mm isotropic resampling the CNN called 100 of 103 HCC and 98 of 100 ICC patients ICC.

**Table S2:** Corrected-mask sensitivity analysis: tumor tissue preserved (each phase masked by the union of the liver and tumor masks) and every model retrained.

| Analysis | Main pipeline (liver mask) | Corrected (liver $\cup$ tumor mask) | Difference or test |
| --- | --- | --- | --- |
| CNN, held-out macro-AUC (n = 56) | 0.919 (0.849–0.973) | 0.902 (0.819–0.967) | −0.017 (−0.055 to 0.017) |
| Radiomics, held-out macro-AUC (n = 56) | 0.902 (0.826–0.960) | 0.942 (0.884–0.984) | +0.040 (−0.002 to 0.091) |
| CNN + radiomics, held-out macro-AUC (n = 56) | 0.952 (0.906–0.985) | 0.963 (0.920–0.991) | +0.011 (−0.016 to 0.042) |
| Full fusion, held-out macro-AUC (n = 56) | 0.951 (0.903–0.984) | 0.957 (0.909–0.989) | +0.006 (−0.022 to 0.038) |
| Out-of-fold macro-AUC, tumor < 90% inside the liver mask (n = 83): CNN / radiomics / CNN + radiomics | 0.934 / 0.877 / 0.924 | 0.914 / 0.924 / 0.938 | — |
| Artifact injected into HCC and ICC (n = 193): shift of p(cHCC-CCA), CNN | +0.25 (0.21 to 0.30) | +0.25 (0.21 to 0.29) | Rule met in both |
| Artifact repaired in cHCC-CCA (n = 85): shift of p(cHCC-CCA), CNN | −0.50 (−0.58 to −0.42) | −0.42 (−0.49 to −0.35) | Rule met in both |
| Smoothing controls, CNN (injected / repaired) | 0.04 / 0.02 | 0.03 / 0.01 | Each < 0.05 required |
| CNN, MCT-LTDiag HCC-vs-ICC AUC (n = 203) | 0.528 (0.448–0.607) | 0.525 (0.445–0.605) | −0.002; $p = 0.92$ |
| Radiomics, MCT-LTDiag HCC-vs-ICC AUC (n = 203) | 0.655 (0.579–0.731) | 0.675 (0.601–0.749) | +0.021; $p = 0.63$ |
| CNN + radiomics, MCT-LTDiag HCC-vs-ICC AUC (n = 203) | 0.578 (0.500–0.657) | 0.571 (0.492–0.650) | −0.007; $p = 0.83$ |
| Full fusion, MCT-LTDiag HCC-vs-ICC AUC (n = 203) | 0.690 (0.617–0.763) | 0.670 (0.596–0.745) | −0.020; $p = 0.42$ |

Post hoc analysis with decision rules fixed before it was run. The corrected pipeline changed the crops of 269 of 278 internal patients; less than 90% of the portal-venous tumor lay inside the liver mask in 52 ICC, 29 HCC, and 21 cHCC-CCA patients. CNN, radiomics (features re-extracted), and both fusions were retrained with the same folds, seeds, and settings. Held-out macro-AUC with bootstrap 95% CI and paired bootstrap difference; counterfactual shifts versus matched smoothing controls with the rules of Section 3.9; MCT-LTDiag AUC with DeLong 95% CI and paired DeLong test. At the internal decision rule, the corrected radiomics, CNN + radiomics, and full-fusion models assigned 192–198 of 203 MCT-LTDiag patients to cHCC-CCA. Main-model MCT-LTDiag AUCs are those of Table 5; the paired differences and $p$-values come from the comparison analysis, whose predictions of the main CNN, a second inference of the same saved model, differ from those of Table 5 by at most $4 \times 10^{-5}$.

**Table S3:** MCT-LTDiag by sex: full fusion versus CNN + radiomics (within-sex analysis post hoc).

| Patients | HCC / ICC | CNN + radiomics | Full fusion | Full fusion − CNN + radiomics |
| --- | --- | --- | --- | --- |
| All | 103 / 100 | 0.578 (0.500–0.657) | 0.690 (0.617–0.763) | +0.112; $p < 0.001$ |
| Men | 82 / 47 | 0.565 (0.463–0.667) | 0.574 (0.473–0.675) | +0.009; $p = 0.68$ |
| Women | 21 / 53 | 0.565 (0.417–0.713) | 0.561 (0.410–0.712) | −0.004; $p = 0.87$ |

HCC-versus-ICC AUC with DeLong 95% CI; difference with paired DeLong test. Sex alone gave an AUC of 0.663 (0.600–0.726). Within each sex, sex cannot separate HCC from ICC; the full-fusion advantage was not detectable within either sex, which is consistent with its arising from the different sex composition of the HCC and ICC groups (82 HCC and 47 ICC men; 21 HCC and 53 ICC women) rather than from imaging. The within-sex analysis is post hoc; the all-patient difference is one of the three pre-specified secondary comparisons, made by paired bootstrap on all 203 patients: full fusion − CNN + radiomics +0.112 (0.044 to 0.178; DeLong $p < 0.001$), radiomics − phase-dropout CNN +0.127 (0.004 to 0.246; DeLong $p = 0.038$), and phase-dropout CNN − original CNN +0.003 (−0.049 to 0.053; DeLong $p = 0.92$). These CIs and DeLong $p$-values are unadjusted; adjusted for the three comparisons, the $p$-values are 0.002, 0.11, and > 0.99 (Bonferroni) and 0.002, 0.057, and 0.92 (Benjamini–Hochberg), so only the full-fusion difference remains significant.

**Table S4:** TRIPOD+AI checklist [1]: where each item is reported.

| Section/topic | Item | Reported in |
| --- | --- | --- |
| Title | 1 | Title |
| Abstract | 2 | Abstract |
| Background | 3a | Sections 1 and 2 |
| Background | 3b | Section 1; research use only (Sections 5.5 and 6) |
| Background | 3c | Not addressed: the public datasets provide no sociodemographic data beyond age and sex |
| Objectives | 4 | Section 1 (three research questions) |
| Data | 5a | Sections 3.2 and 3.3; Table 1 |
| Data | 5b | Sections 3.2 and 3.3 (collection periods reported by the source publications) |
| Participants | 6a | Sections 3.2 and 3.3; Table 1 |
| Participants | 6b | Sections 3.2 and 3.3 |
| Participants | 6c | Section 3.3 (prior chemotherapy or TACE); analysis without treated patients in Section 4.8 and Table S1 |
| Data preparation | 7 | Sections 3.1 (reproduction and checksum checks) and 3.4; dataset audit in Sections 3.9 and 4.6, Table 4, and Supplementary Methods S5 |
| Outcome | 8a | Sections 3.2 and 3.3 (PLC-CECT histological or cytological; MCT-LTDiag pathological or clinical; HCC-TACE-Seg confirmed HCC) |
| Outcome | 8b | Sections 3.2 and 3.4.2 (diagnoses and annotations by the source institutions) |
| Outcome | 8c | Not reported by the source datasets |
| Predictors | 9a | Sections 3.5–3.7 |
| Predictors | 9b | Sections 3.4–3.7 |
| Predictors | 9c | Not reported by the source datasets: the tumor masks were drawn by two radiologists of the source study (Section 3.4.2), and blinding to the diagnosis was not described; all predictors were then computed automatically |
| Sample size | 10 | Section 3.11 |
| Missing data | 11 | Sections 3.2, 3.3, 3.7, 3.10, and 4.10 |
| Analytical methods | 12a | Sections 3.2 and 3.11 |
| Analytical methods | 12b | Sections 3.4–3.8; Supplementary Methods S2–S4 |
| Analytical methods | 12c | Sections 3.5–3.7 (settings fixed in advance; no hyperparameter search) and Section 3.11 |
| Analytical methods | 12d | Not applicable: single-center development; each external cohort analyzed separately (Sections 4.8 and 4.10) |
| Analytical methods | 12e | Sections 3.10 and 3.11; Supplementary Methods S7 |
| Analytical methods | 12f | Section 3.1: no recalibration or updating |
| Analytical methods | 12g | Availability of Data and Materials (public code) |
| Class imbalance | 13 | Sections 3.5–3.7 (class-weighted loss, balanced class weights) |
| Fairness | 14 | No fairness-specific methods; external results by sex in Table S3 |

| Section/topic | Item | Reported in |
| --- | --- | --- |
| Model output | 15 | Sections 3.7 and 3.10 (probabilities; most probable class) |
| Training versus evaluation | 16 | Table 1; Sections 3.2 and 3.3 |
| Ethical approval | 17 | Ethics Approval |
| Funding | 18a | Funding Statement |
| Conflicts of interest | 18b | Conflicts of Interest |
| Protocol | 18c | Section 3.1: no published protocol; each analysis was planned in a dated analysis log |
| Registration | 18d | Section 3.1: not registered |
| Data sharing | 18e | Availability of Data and Materials |
| Code sharing | 18f | Availability of Data and Materials |
| Patient and public involvement | 19 | Section 3.1: no involvement |
| Participants | 20a | Sections 3.2 and 3.3; Figure 1 |
| Participants | 20b | Sections 3.2 and 3.3; Table 1 |
| Participants | 20c | Table 1 |
| Model development | 21 | Sections 3.2, 4.2, 4.8, and 4.10; Tables 2 and 5; Supplementary Table S10 |
| Model specification | 22 | Availability of Data and Materials (code public; trained weights on request) |
| Model performance | 23a | Tables 2, 3, 5, and 6; Figures 3, 4, and 7; subgroups in Figure 4 and Tables S1–S3 and S11; equalized and acquisition-matched retraining in Tables S5 and S7; training seeds in Table S8; all 18 internal DeLong tests in Table S12 |
| Model performance | 23b | Not applicable (no clustering examined) |
| Model updating | 24 | Not applicable (no updating) |
| Interpretation | 25 | Sections 5.1–5.4 |
| Limitations | 26 | Section 5.6 |
| Usability | 27a | Sections 4.5 and 5.4 (missing phases and inputs) |
| Usability | 27b | Not applicable: the models are not intended for clinical use (Sections 5.5 and 6) |
| Usability | 27c | Sections 5.5 and 5.6 |

Item numbers and topics follow the TRIPOD+AI checklist; sections, tables, and figures refer to the revised manuscript, and the Supplementary Methods and Tables S1–S3 and S5–S12 to this file.

**Table S5:** Retraining with slice density equalized across classes and phases (decision rules fixed before the run).

| Analysis | Main pipeline | Equalized slice density | Difference or test |
| --- | --- | --- | --- |
| Class medians of liver slices ÷ liver width, max/min: non-contrast / arterial / portal venous / delayed | 5.43 / 2.22 / 2.30 / 2.15 | 1.011 / 1.003 / 1.002 / 1.004 | Rule (≤ 1.25 in every phase) met |
| Median slices, non-contrast (HCC / ICC / cHCC-CCA) | 77 / 200 / 34 | 134 / 121 / 120 | — |
| Median slices, portal venous (HCC / ICC / cHCC-CCA) | 93 / 195 / 126 | 135 / 121 / 125 | — |
| Slice-count-only model, held-out macro-AUC (n = 56) | 0.853 | 0.678 | — |
| Slice-count-only model, out-of-fold HCC-vs-ICC AUC of its three-class scores | 0.917 | 0.621 | — |
| CNN, held-out macro-AUC (n = 56) | 0.919 (0.849–0.973) | 0.873 (0.793–0.942) | −0.046 (−0.128 to 0.027) |
| Radiomics, held-out macro-AUC (n = 56) | 0.902 (0.826–0.960) | 0.922 (0.856–0.973) | +0.020 (−0.023 to 0.071) |
| CNN + radiomics, held-out macro-AUC (n = 56) | 0.952 (0.906–0.985) | 0.934 (0.872–0.978) | −0.018 (−0.061 to 0.024) |
| Full fusion, held-out macro-AUC (n = 56) | 0.951 (0.903–0.984) | 0.937 (0.875–0.980) | −0.015 (−0.060 to 0.024) |
| Out-of-fold macro-AUC, original folds (n = 222): CNN / radiomics / CNN + radiomics / full fusion | 0.943 / 0.919 / 0.955 / 0.961 | 0.865 / 0.916 / 0.940 / 0.942 | — |
| Artifact injected into HCC and ICC (n = 193): shift of p(cHCC-CCA), CNN | +0.25 (0.21 to 0.30)† | +0.087 (0.067 to 0.107) | meets the thresholds |
| Artifact repaired in cHCC-CCA (n = 85): shift of p(cHCC-CCA), CNN | −0.50 (−0.58 to −0.42)† | +0.014 (0.006 to 0.023) | does not meet the thresholds |
| Artifact injected into HCC and ICC (n = 193): shift of p(cHCC-CCA), Radiomics | −0.02 (−0.06 to 0.01)† | +0.195 (0.148 to 0.242) | meets the thresholds |
| Artifact repaired in cHCC-CCA (n = 85): shift of p(cHCC-CCA), Radiomics | −0.16 (−0.22 to −0.10)† | +0.002 (−0.009 to 0.014) | does not meet the thresholds |
| Artifact injected into HCC and ICC (n = 193): shift of p(cHCC-CCA), CNN + radiomics | +0.19 (0.15 to 0.23)† | +0.150 (0.111 to 0.193) | meets the thresholds |
| Artifact repaired in cHCC-CCA (n = 85): shift of p(cHCC-CCA), CNN + radiomics | −0.41 (−0.48 to −0.34)† | +0.002 (−0.008 to 0.013) | does not meet the thresholds |
| CNN, MCT-LTDiag HCC-vs-ICC AUC (n = 203) | 0.528 (0.448–0.607) | 0.538 (0.458–0.618) | +0.010; $p = 0.78$ |
| Radiomics, MCT-LTDiag HCC-vs-ICC AUC (n = 203) | 0.655 (0.579–0.731) | 0.474 (0.394–0.554) | −0.181; $p < 0.001$ |
| CNN + radiomics, MCT-LTDiag HCC-vs-ICC AUC (n = 203) | 0.578 (0.500–0.657) | 0.510 (0.430–0.590) | −0.069; $p = 0.17$ |

| Analysis | Main pipeline | Equalized slice density | Difference or test |
| --- | --- | --- | --- |
| Full fusion, MCT-LTDiag HCC-vs-ICC AUC (n = 203) | 0.690 (0.617–0.763) | 0.649 (0.573–0.725) | −0.041; $p = 0.15$ |
| MCT-LTDiag patients called cHCC-CCA by CNN + radiomics (of 103 HCC / 100 ICC) | 47 / 50 | 101 / 97 | — |

Before cropping, every scan was resampled along the slice axis so that its ratio of liver slices to liver width equaled 0.447, the median of the development portal-venous scans; all models were retrained with the main protocol (Supplementary Methods S6). Held-out macro-AUC with bootstrap 95% CI and paired bootstrap difference; MCT-LTDiag AUC with DeLong 95% CI and paired DeLong test. Artifact shifts in the equalized pipeline are against the unaltered equalized scan, with patient-level bootstrap 95% CIs and the thresholds of the counterfactual test (mean shift of at least 0.05 in the expected direction, CI excluding zero). †Main pipeline: counterfactual test against its matched smoothing control (Section 4.7 of the manuscript). Main-model MCT-LTDiag AUCs are those of Table 5; the paired differences and $p$-values come from the comparison analysis, whose predictions of the main CNN, a second inference of the same saved model, differ from those of Table 5 by at most $4 \times 10^{-5}$. Figure 5C of the manuscript gives 0.922 for a two-class slice-count model fitted to HCC and ICC only; the 0.917 here uses the three-class scores of the slice-count model of this table.

**Table S6:** Counterfactual test: criteria per model and condition, the two readings of the written rule, and the replications.

| Model and condition | Shift vs. matched control (95% CI) | Matched control alone | Shift criteria met | Control < 0.05 | Reading per condition |
| --- | --- | --- | --- | --- | --- |
| CNN: HCC made ICC-like in slice density (n = 94) | +0.92 (0.81 to 1.03) | 0.12 | Yes | No | Not interpretable |
| CNN: ICC made HCC-like in slice density (n = 99) | −0.57 (−0.66 to −0.49) | 0.12 | Yes | No | Not interpretable |
| CNN: Artifact injected into HCC and ICC (n = 193) | +0.25 (0.21 to 0.30) | 0.04 | Yes | Yes | Criteria met |
| CNN: Artifact repaired in cHCC-CCA (n = 85) | −0.50 (−0.58 to −0.42) | 0.02 | Yes | Yes | Criteria met |
| Radiomics: HCC made ICC-like in slice density (n = 94) | +0.23 (0.14 to 0.32) | 0.15 | Yes | No | Not interpretable |
| Radiomics: ICC made HCC-like in slice density (n = 99) | −0.25 (−0.35 to −0.15) | 0.22 | Yes | No | Not interpretable |
| Radiomics: Artifact injected into HCC and ICC (n = 193) | −0.02 (−0.06 to 0.01) | 0.15 | No | No | Not interpretable |
| Radiomics: Artifact repaired in cHCC-CCA (n = 85) | −0.16 (−0.22 to −0.10) | 0.04 | Yes | Yes | Criteria met |
| CNN + radiomics: HCC made ICC-like in slice density (n = 94) | +0.82 (0.72 to 0.93) | 0.09 | Yes | No | Not interpretable |
| CNN + radiomics: ICC made HCC-like in slice density (n = 99) | −0.49 (−0.59 to −0.39) | 0.14 | Yes | No | Not interpretable |
| CNN + radiomics: Artifact injected into HCC and ICC (n = 193) | +0.19 (0.15 to 0.23) | 0.06 | Yes | No | Not interpretable |
| CNN + radiomics: Artifact repaired in cHCC-CCA (n = 85) | −0.41 (−0.48 to −0.34) | 0.02 | Yes | Yes | Criteria met |
| Replication, tumor tissue preserved (corrected masks, retrained): CNN, artifact injected into HCC and ICC (n = 193) | +0.25 (0.21 to 0.29) | 0.03 | Yes | Yes | Criteria met |
| Replication, tumor tissue preserved (corrected masks, retrained): CNN, artifact repaired in cHCC-CCA (n = 85) | −0.42 (−0.49 to −0.35) | 0.01 | Yes | Yes | Criteria met |
| Blur response after equalized retraining (same slice counts): CNN, artifact injected into HCC and ICC (n = 193) | +0.09 (0.07 to 0.11) | — | Yes | — | Blur response, not a geometry replication |
| Blur response after equalized retraining (same slice counts): CNN, artifact repaired in cHCC-CCA (n = 85) | +0.01 (0.01 to 0.02) | — | No | — | Blur response, not a geometry replication |

| Model and condition | Shift vs. matched control (95% CI) | Matched control alone | Shift criteria met | Control < 0.05 | Reading per condition |
| --- | --- | --- | --- | --- | --- |
| Slab-averaged thick reconstruction (frozen models): CNN, artifact injected into HCC and ICC (n = 188) | +0.28 (0.24 to 0.33) | 0.04 | Yes | Yes | Criteria met |
| Slab-averaged thick reconstruction (frozen models): Radiomics, artifact injected into HCC and ICC (n = 188) | −0.02 (−0.06 to 0.03) | 0.29 | No | No | Not interpretable |
| Slab-averaged thick reconstruction (frozen models): CNN + radiomics, artifact injected into HCC and ICC (n = 188) | +0.22 (0.17 to 0.26) | 0.10 | Yes | No | Not interpretable |

Shift: mean paired change of p(ICC) − p(HCC) for slice density and of p(cHCC-CCA) for the artifact, relative to the matched smoothing control (same resampling down and back), with patient-level bootstrap 95% CIs. Shift criteria: expected direction, mean shift of at least 0.05, and CI excluding zero. Matched control alone: mean absolute change caused by the smoothing control. Not interpretable: the matched control moved the score by 0.05 or more. Reliance was to be claimed only if both directions of a pair met the shift criteria and their controls moved the score by less than 0.05. Reading per condition: each condition judged against its own matched control, as the implementation notes written before the run specified; under this reading only the CNN's artifact pair meets every criterion. Coded verdict: the analysis code applied the control requirement to all four conditions of a model at once and returned "not interpretable" for every model, because the slice-density controls exceeded 0.05. Replications: the corrected-mask pipeline (all models retrained with the tumor preserved; Table S2) and equalized retraining (Table S5; shift against the unaltered equalized scan). After equalization the injected and the unaltered scans have the same number of slices, so that row measures the response to the blur of the down-and-up resampling, the quantity the smoothing control of the main test removes; it is not a replication of the geometry effect. Slab-averaged thick reconstruction (pre-specified): the non-contrast scan of each HCC and ICC patient was slab-averaged to 0.29 × its portal-venous slice count (each new slice the overlap-weighted mean of the slices it covers), and the matched control averaged and then interpolated back to the original count; patients whose non-contrast scan already had fewer slices were left out.

**Table S7:** Acquisition-matched tests: internal scans given the anatomically estimated slice spacing of MCT-LTDiag (decision rules fixed before the runs).

| Analysis | Main pipeline (unchanged scans) | MCT-LTDiag spacing | Difference (95% CI), test, or reading |
| --- | --- | --- | --- |
| **Frozen models, internal scans at MCT-LTDiag spacing** | | | |
| Class medians of liver slices ÷ liver width after slab averaging, max/min: non-contrast / arterial / portal venous / delayed | — | 1.020 / 1.004 / 1.002 / 1.002 | Within 1.25-fold |
| CNN + radiomics, held-out HCC-vs-ICC AUC (n = 39) (primary outcome) | 0.947 (0.887–1.000) | 0.795 (0.643–0.946) | −0.153 (−0.274 to −0.050); 41% of the external loss |
| CNN, held-out HCC-vs-ICC AUC (n = 39) | 0.962 (0.911–1.000) | 0.767 (0.610–0.924) | −0.195 (−0.326 to −0.069); 45% of the external loss |
| Radiomics, held-out HCC-vs-ICC AUC (n = 39) | 0.863 (0.751–0.976) | 0.750 (0.590–0.910) | −0.113 (−0.230 to −0.011); 54% of the external loss |
| CNN + radiomics, held-out HCC-vs-ICC AUC, blur-only control | 0.947 | 0.932 (0.856–1.000) | −0.016 (−0.068 to 0.026) |
| CNN, held-out HCC-vs-ICC AUC, blur-only control | 0.962 | 0.883 (0.777–0.989) | −0.079 (−0.180 to −0.003) |
| Radiomics, held-out HCC-vs-ICC AUC, blur-only control | 0.863 | 0.753 (0.591–0.914) | −0.111 (−0.235 to 0.003) |
| CNN + radiomics, out-of-fold HCC-vs-ICC AUC (n = 154) | 0.963 | 0.765 | −0.198 (−0.269 to −0.135) |
| CNN, out-of-fold HCC-vs-ICC AUC (n = 154) | 0.957 | 0.763 | −0.194 (−0.267 to −0.127) |
| Radiomics, out-of-fold HCC-vs-ICC AUC (n = 154) | 0.944 | 0.810 | −0.133 (−0.200 to −0.076) |
| CNN + radiomics, held-out three-class macro-AUC (n = 56) | 0.952 | 0.735 | −0.217 (−0.310 to −0.129) |
| CNN, held-out three-class macro-AUC (n = 56) | 0.919 | 0.689 | −0.230 (−0.328 to −0.138) |
| Radiomics, held-out three-class macro-AUC (n = 56) | 0.902 | 0.796 | −0.106 (−0.189 to −0.030) |
| CNN + radiomics, HCC patients called HCC/ICC/cHCC-CCA (all 278) | 81/4/9 | 76/7/11 | Blur-only control: 33/31/30 |
| CNN + radiomics, ICC patients called HCC/ICC/cHCC-CCA (all 278) | 8/89/2 | 42/15/42 | Blur-only control: 0/92/7 |
| CNN + radiomics, cHCC-CCA patients called HCC/ICC/cHCC-CCA (all 278) | 9/6/70 | 42/2/41 | Blur-only control: 3/14/68 |
| **All models retrained, all scans at MCT-LTDiag spacing** | | | |

| Analysis | Main pipeline (unchanged scans) | MCT-LTDiag spacing | Difference (95% CI), test, or reading |
| --- | --- | --- | --- |
| Class medians of liver slices ÷ liver width, max/min: non-contrast / arterial / portal venous / delayed | 5.43 / 2.22 / 2.30 / 2.15 | 1.006 / 1.005 / 1.002 / 1.002 | Within 1.25-fold |
| Slice-count-only model, held-out macro-AUC (n = 56) | 0.853 | 0.661 | — |
| CNN, held-out macro-AUC (n = 56) | 0.919 (0.849–0.973) | 0.802 (0.707–0.888) | −0.117 (−0.212 to −0.034) |
| Radiomics, held-out macro-AUC (n = 56) | 0.902 (0.826–0.960) | 0.910 (0.841–0.965) | +0.007 (−0.057 to 0.074) |
| CNN + radiomics, held-out macro-AUC (n = 56) | 0.952 (0.906–0.985) | 0.905 (0.835–0.961) | −0.047 (−0.103 to 0.002) |
| Full fusion, held-out macro-AUC (n = 56) | 0.951 (0.903–0.984) | 0.906 (0.830–0.966) | −0.045 (−0.115 to 0.013) |
| Out-of-fold macro-AUC (n = 222): CNN / radiomics / CNN + radiomics / full fusion | 0.943 / 0.919 / 0.955 / 0.961 | 0.753 / 0.838 / 0.838 / 0.862 | — |
| CNN + radiomics, held-out HCC-vs-ICC AUC (n = 39) | 0.947 | 0.929 | — |
| CNN + radiomics, out-of-fold HCC-vs-ICC AUC (n = 154) | 0.963 | 0.878 | — |
| CNN, MCT-LTDiag HCC-vs-ICC AUC (n = 203) | 0.528 (0.448–0.607) | 0.506 (0.426–0.586) | −0.022; $p = 0.60$ |
| Radiomics, MCT-LTDiag HCC-vs-ICC AUC (n = 203) | 0.655 (0.579–0.731) | 0.631 (0.554–0.707) | −0.024; $p = 0.61$ |
| CNN + radiomics, MCT-LTDiag HCC-vs-ICC AUC (n = 203) | 0.578 (0.500–0.657) | 0.627 (0.550–0.703) | +0.048; $p = 0.30$ |
| Full fusion, MCT-LTDiag HCC-vs-ICC AUC (n = 203) | 0.690 (0.617–0.763) | 0.698 (0.627–0.770) | +0.008; $p = 0.78$ |
| MCT-LTDiag patients called cHCC-CCA by CNN + radiomics (of 103 HCC / 100 ICC) | 47 / 50 | 96 / 95 | — |
| CNN, thick non-contrast injected before the spacing change (n = 193): shift of p(cHCC-CCA) | — | +0.043 (0.030 to 0.058) | Does not meet the thresholds |
| Radiomics, thick non-contrast injected before the spacing change (n = 193): shift of p(cHCC-CCA) | — | +0.101 (0.070 to 0.134) | Meets the thresholds |
| CNN + radiomics, thick non-contrast injected before the spacing change (n = 193): shift of p(cHCC-CCA) | — | +0.068 (0.047 to 0.090) | Meets the thresholds |

Notes to Table S7. MCT-LTDiag spacing: every internal scan was slab-averaged along the slice axis to the median ratio of liver slices to liver width of the 203 MCT-LTDiag patients (0.117; 5 mm slices), wherever it was denser; blur-only control: the same averaging, then linear interpolation back to the original slice count. HCC-vs-ICC AUC of the score $p(HCC)/[p(HCC) + p(ICC)]$ with DeLong 95% CI; differences are paired bootstrap 95% CIs (2,000 resamples). Share of the external loss (the AUC drop as a fraction of the internal–external gap, not a causal share): (unchanged − MCT-like) ÷ (unchanged − MCT-LTDiag AUC of the main pipeline), with a post hoc bootstrap 95% CI over both cohorts (2,000 resamples, seed 42): CNN + radiomics 41% (12–88%) held-out and 51% (33–75%) out of fold (also post hoc). Pre-specified rule for the primary outcome: most of the external loss if the AUC falls below 0.763 with the CI excluding zero, part of it if the CI excludes zero above 0.763; reading, as coded before the run: "explains part of the external loss", which describes the size of the drop, not how much of the external failure acquisition causes. Retrained rows: pre-specified reading "acquisition geometry is not the main cause of the external failure" (internal change of CNN + radiomics not established on the held-out set, external discrimination not improved); the CNN alone and the out-of-fold values fell. Development patients out-of-fold, held-out patients with the five-model ensemble. In one MCT-LTDiag patient the tumor mask, which already lay 97% outside the primary crop, vanished when its slices were interpolated, and its radiomic features were imputed. Main-model MCT-LTDiag AUCs are those of Table 5; the paired differences and *p*-values come from the comparison analysis, whose predictions of the main CNN, a second inference of the same saved model, differ from those of Table 5 by at most $4 \times 10^{-5}$.

**Table S8:** Training-seed variability of the main CNN and the fusions.

| Training seed | CNN, held-out | CNN, out-of-fold | CNN + radiomics, held-out | CNN + radiomics, out-of-fold | Full fusion, held-out | Full fusion, out-of-fold |
| --- | --- | --- | --- | --- | --- | --- |
| Seed 42, saved main models | 0.919 | 0.943 | 0.952 | 0.955 | 0.951 | 0.961 |
| Seed 42, retrained | 0.916 | 0.924 | 0.951 | 0.949 | 0.949 | 0.955 |
| Seed offset +1000 | 0.897 | 0.921 | 0.945 | 0.950 | 0.940 | 0.954 |
| Seed offset +2000 | 0.917 | 0.922 | 0.945 | 0.944 | 0.943 | 0.950 |
| Seed offset +3000 | 0.911 | 0.920 | 0.944 | 0.948 | 0.937 | 0.950 |
| Seed offset +4000 | 0.912 | 0.919 | 0.948 | 0.946 | 0.941 | 0.950 |
| Seed offset +5000 | 0.900 | 0.913 | 0.948 | 0.944 | 0.938 | 0.950 |
| Six training seeds (saved + five new): mean ± SD | 0.910 ± 0.009 | 0.923 ± 0.010 | 0.947 ± 0.003 | 0.948 ± 0.004 | 0.942 ± 0.005 | 0.952 ± 0.005 |
| Range over seeds 42, +1000, +2000 (plan) | 0.022 | 0.021 | 0.007 | 0.011 | 0.011 | 0.012 |

Macro-AUC on the held-out set ($n = 56$) and out-of-fold ($n = 222$). The phase-dropout CNN was retrained with the main protocol, the same folds, and the same inner validation splits; only the training seed changed (initialization, data order, augmentation, and dropout draws), offset per fold. The fusions were refitted on each seed's out-of-fold CNN probabilities and the saved radiomics probabilities. "Seed 42, retrained" uses the seed of the saved models with the training code of the revision, which, unlike the original run, seeds the data-loader workers and does not use cuDNN autotuning; it shows retraining variation with the same seed, not GPU non-determinism alone. Pre-specified statement: the 0.013 spread of the three CNN candidates is within the seed-to-seed variability (range across seeds 42, +1000, and +2000: 0.022). The saved models reproduced their predictions (largest difference $2 \times 10^{-5}$).

**Table S9:** MCT-LTDiag: every mitigation comparison (HCC versus ICC, n = 203; two added post hoc).

| Comparison | AUC difference (95% CI) | DeLong $p$ | Benjamini–Hochberg-adjusted $p$ |
| --- | --- | --- | --- |
| **radiomics mitigation (9 comparisons)** | | | |
| Radiomics with ComBat vs. Radiomics | −0.104 (−0.183 to −0.024) | 0.01 | 0.09 |
| Robust radiomics vs. Radiomics | +0.036 (−0.039 to 0.110) | 0.32 | 0.57 |
| Robust radiomics with ComBat vs. Radiomics | −0.036 (−0.130 to 0.052) | 0.44 | 0.57 |
| CNN + radiomics with ComBat vs. CNN + radiomics | −0.030 (−0.090 to 0.028) | 0.31 | 0.57 |
| CNN + robust radiomics vs. CNN + radiomics | +0.028 (−0.023 to 0.081) | 0.27 | 0.57 |
| CNN + robust radiomics with ComBat vs. CNN + radiomics | +0.004 (−0.065 to 0.071) | 0.90 | 0.90 |
| Full fusion with ComBat vs. Full fusion | −0.039 (−0.085 to 0.004) | 0.08 | 0.37 |
| Full fusion, robust radiomics vs. Full fusion | +0.005 (−0.029 to 0.037) | 0.77 | 0.87 |
| Full fusion, robust radiomics with ComBat vs. Full fusion | −0.017 (−0.062 to 0.027) | 0.44 | 0.57 |
| **CNN mitigation and no non-contrast (17 comparisons)** | | | |
| Phase-dropout CNN + histogram matching vs. Phase-dropout CNN | +0.007 (−0.022 to 0.037) | 0.64 | 0.67 |
| Scanner-variation CNN vs. Phase-dropout CNN | +0.017 (−0.032 to 0.063) | 0.49 | 0.64 |
| Scanner-variation CNN + histogram matching vs. Phase-dropout CNN | +0.021 (−0.029 to 0.069) | 0.41 | 0.63 |
| CNN without non-contrast phase vs. Phase-dropout CNN | +0.042 (−0.012 to 0.094) | 0.12 | 0.29 |
| Radiomics without non-contrast phase vs. Radiomics | +0.058 (−0.011 to 0.131) | 0.10 | 0.29 |
| CNN + radiomics, CNN with histogram matching vs. CNN + radiomics | +0.022 (−0.009 to 0.051) | 0.16 | 0.33 |
| CNN + radiomics, scanner-variation CNN vs. CNN + radiomics | +0.035 (−0.007 to 0.080) | 0.11 | 0.29 |
| CNN + radiomics, scanner-variation CNN with histogram matching vs. CNN + radiomics | +0.044 (0.000 to 0.090) | 0.06 | 0.29 |
| CNN + radiomics without non-contrast phase vs. CNN + radiomics | +0.087 (0.012 to 0.160) | 0.02 | 0.29 |
| Pre-specified mitigated CNN + radiomics (scanner-variation CNN, robust radiomics with ComBat) vs. CNN + radiomics | +0.022 (−0.059 to 0.100) | 0.59 | 0.67 |

| Comparison | AUC difference (95% CI) | DeLong $p$ | Benjamini–Hochberg-adjusted $p$ |
| --- | --- | --- | --- |
| Post hoc mitigated CNN + radiomics (scanner-variation CNN, robust radiomics) vs. CNN + radiomics | +0.057 (−0.011 to 0.124) | 0.10 | 0.29 |
| Full fusion, CNN with histogram matching vs. Full fusion | +0.008 (−0.015 to 0.028) | 0.48 | 0.64 |
| Full fusion, scanner-variation CNN vs. Full fusion | +0.015 (−0.011 to 0.040) | 0.24 | 0.41 |
| Full fusion, scanner-variation CNN with histogram matching vs. Full fusion | +0.021 (−0.004 to 0.047) | 0.11 | 0.29 |
| Full fusion without non-contrast phase vs. Full fusion | +0.027 (−0.016 to 0.068) | 0.21 | 0.39 |
| Pre-specified mitigated full fusion (scanner-variation CNN, robust radiomics with ComBat) vs. Full fusion | −0.015 (−0.070 to 0.037) | 0.58 | 0.67 |
| Post hoc mitigated full fusion (scanner-variation CNN, robust radiomics) vs. Full fusion | +0.006 (−0.038 to 0.048) | 0.77 | 0.77 |

Paired differences of the HCC-vs-ICC AUC against the reference model of the same type, with paired bootstrap 95% CIs and paired DeLong tests; Benjamini–Hochberg adjustment within each of the two families, one per analysis run (radiomics mitigation; CNN mitigation and models without the non-contrast phase); the two comparisons marked post hoc were added after the plan. Reference models: phase-dropout CNN, radiomics without shape features, and their fusions. Models without the non-contrast phase gave the highest external AUCs (radiomics 0.713, full fusion 0.717), none significantly better after adjustment.

**Table S10:** HCC-TACE-Seg: HCC recognized and predicted classes after each pipeline correction (89 patients without mixed-scan inputs).

| Model | Initial external pipeline | + intensity window matched | + axis order fixed (1 mm isotropic) | + internal geometry rules (native slices) |
| --- | --- | --- | --- | --- |
| Original CNN | 0 (0/56/33) | 0 (0/55/34) | 0 (0/53/36) | 9 (9/34/46) |
| Phase-dropout CNN (main) | 1 (1/84/4) | 1 (1/85/3) | 0 (0/86/3) | 47 (47/32/10); 0.53 (0.42–0.63) |
| Single-phase CNN | 5 (5/73/11) | 3 (3/74/12) | 4 (4/68/17) | 59 (59/19/11) |
| Radiomics | — | 85 (85/0/4) | 85 (85/0/4) | 84 (84/1/4); 0.94 (0.87–0.98) |
| Radiomics, training medians only (control) | — | 0 (0/0/89) | — | — |
| CNN + radiomics | — | 11 (11/77/1) | 7 (7/79/3) | 67 (67/17/5); 0.75 (0.65–0.84) |
| Full fusion, observed age and sex | — | 27 (27/62/0) | 30 (30/57/2) | 66 (66/19/4); 0.74 (0.64–0.83) |
| Full fusion, age and sex = training medians | — | 56 (56/33/0) | 52 (52/34/3) | 84 (84/1/4) |

Number of the 89 HCC patients predicted HCC, followed by the predicted HCC/ICC/cHCC-CCA counts; sensitivity and exact 95% CI for the primary corrected setting. The earlier steps changed the number of HCC patients recognized by each CNN by at most two and its predicted class counts by at most six; only the last step, which kept the native 2.5 mm slices and applied the internal in-plane pixel size (0.78 mm) and crop rules instead of 1 mm isotropic resampling, changed the CNN predictions substantially, and in it slice spacing, pixel size, and crop construction changed together; the cohort contains only HCC, so these numbers do not measure discrimination. All 103 patients, primary corrected: main CNN 51, CNN + radiomics 73, full fusion with observed age and sex 76. —, not evaluated.

**Table S11:** Performance by thirds of in-plane tumor extent (post hoc).

| Model, cohort, and third | Patients | HCC/ICC/cHCC-CCA | Macro-AUC (95% CI) | Accuracy |
| --- | --- | --- | --- | --- |
| CNN + radiomics, out-of-fold, small third | 74 | 13/36/25 | 0.940 (0.885–0.983) | 0.85 |
| CNN + radiomics, out-of-fold, medium third | 80 | 27/31/22 | 0.962 (0.918–0.993) | 0.90 |
| CNN + radiomics, out-of-fold, large third | 68 | 35/12/21 | 0.945 (0.885–0.989) | 0.90 |
| CNN + radiomics, held-out, small third | 19 | 2/10/7 | 0.916 (0.822–0.981) | 0.79 |
| CNN + radiomics, held-out, medium third | 17 | 6/7/4 | 0.976 (0.904–1.000) | 0.82 |
| CNN + radiomics, held-out, large third | 20 | 11/3/6 | 0.899 (0.767–1.000) | 0.75 |
| Phase-dropout CNN, out-of-fold, small third | 74 | 13/36/25 | 0.938 (0.890–0.978) | 0.84 |
| Phase-dropout CNN, out-of-fold, medium third | 80 | 27/31/22 | 0.949 (0.909–0.983) | 0.85 |
| Phase-dropout CNN, out-of-fold, large third | 68 | 35/12/21 | 0.937 (0.888–0.977) | 0.82 |
| Phase-dropout CNN, held-out, small third | 19 | 2/10/7 | 0.908 (0.789–1.000) | 0.79 |
| Phase-dropout CNN, held-out, medium third | 17 | 6/7/4 | 0.950 (0.845–1.000) | 0.82 |
| Phase-dropout CNN, held-out, large third | 20 | 11/3/6 | 0.835 (0.656–0.982) | 0.75 |

In-plane tumor extent: largest in-plane extent of the portal-venous tumor mask in pixels, which, unlike the voxel count, does not depend on slice spacing; thirds over all 278 patients (cut-offs 72 and 116 pixels), unlike the development-set cut-offs of Figure 4B. Bootstrap 95% CI, 2,000 resamples. The class mix differs strongly between thirds (small tumors mostly ICC, large mostly HCC), so the thirds are also class strata.

**Table S12:** Held-out PLC-CECT set: all 18 per-class DeLong comparisons of the main models (exploratory).

| Comparison | Class (one vs. rest) | AUC, first model | AUC, second model | DeLong $p$ | Bonferroni-adjusted $p$ | Benjamini–Hochberg-adjusted $p$ |
|---|---|---|---|---|---|---|
| CNN vs. radiomics | HCC | 0.898 | 0.883 | 0.7893 | > 0.99 | 0.88 |
| CNN vs. radiomics | ICC | 0.962 | 0.858 | 0.0461 | 0.83 | 0.25 |
| CNN vs. radiomics | cHCC-CCA | 0.897 | 0.965 | 0.1524 | > 0.99 | 0.39 |
| CNN vs. CNN + radiomics | HCC | 0.898 | 0.935 | 0.1893 | > 0.99 | 0.43 |
| CNN vs. CNN + radiomics | ICC | 0.962 | 0.963 | 0.9628 | > 0.99 | 0.96 |
| CNN vs. CNN + radiomics | cHCC-CCA | 0.897 | 0.959 | 0.0547 | 0.98 | 0.25 |
| CNN vs. full fusion | HCC | 0.898 | 0.926 | 0.3533 | > 0.99 | 0.64 |
| CNN vs. full fusion | ICC | 0.962 | 0.958 | 0.8297 | > 0.99 | 0.88 |
| CNN vs. full fusion | cHCC-CCA | 0.897 | 0.970 | 0.0952 | > 0.99 | 0.34 |
| Radiomics vs. CNN + radiomics | HCC | 0.883 | 0.935 | 0.1357 | > 0.99 | 0.39 |
| Radiomics vs. CNN + radiomics | ICC | 0.858 | 0.963 | 0.0111 | 0.20 | 0.13 |
| Radiomics vs. CNN + radiomics | cHCC-CCA | 0.965 | 0.959 | 0.7567 | > 0.99 | 0.88 |
| Radiomics vs. full fusion | HCC | 0.883 | 0.926 | 0.2648 | > 0.99 | 0.53 |
| Radiomics vs. full fusion | ICC | 0.858 | 0.958 | 0.0141 | 0.25 | 0.13 |
| Radiomics vs. full fusion | cHCC-CCA | 0.965 | 0.970 | 0.8074 | > 0.99 | 0.88 |
| CNN + radiomics vs. full fusion | HCC | 0.935 | 0.926 | 0.4932 | > 0.99 | 0.74 |
| CNN + radiomics vs. full fusion | ICC | 0.963 | 0.958 | 0.5417 | > 0.99 | 0.75 |
| CNN + radiomics vs. full fusion | cHCC-CCA | 0.959 | 0.970 | 0.4518 | > 0.99 | 0.74 |

Paired DeLong tests of the one-versus-rest AUCs on the 56 held-out patients for the six pairs of the four main models and the three classes, with Bonferroni and Benjamini–Hochberg adjustments over all 18 tests; none is significant after either adjustment. CNN, phase-dropout CNN (main); radiomics without shape features; full fusion, CNN + radiomics with age and sex. Adjusted values were computed from the unrounded $p$-values. Table 3 of the manuscript gives the smallest Benjamini–Hochberg-adjusted $p$ of each pair.
